# Smart ring and continuous glucose monitoring during initiation of GLP-1-based therapy: a prospective clinical pilot and a retrospective matched analysis of 7,545 ring users

**DOI:** 10.64898/2026.11.25.26368941

**Authors:** Aditi Shanmugam, Aditi Kumar, FNU Murlidhar, Nihav Dhawale, Debasrija Mondal, Bhuvan Srinivasan, Aditi Bhattacharya, Stephanie Zawada, Rahul Pannala, Vinayak Narasimhan

## Abstract

**Background:** Obesity medications acting on the glucagon-like peptide-1 (GLP-1) receptor reduce weight, raise heart rate and lower glucose. We evaluated whether a smart ring and a continuous glucose monitor (CGM) can follow patients between clinic visits when starting treatment, and whether the ring tracks these effects.

**Methods:** This was a prospective, single-center, observational pilot study. Fourteen adults without diabetes (median body mass index 36.9 kg/m^2^) starting these medications wore an Ultrahuman Ring and M1 CGM. We compared the first 90 days on medication with the 14 days before, as medians with exact 95% confidence intervals (CIs). A retrospective analysis compared 7,545 ring users who logged these medications with controls matched on age, sex, body mass index and pre-treatment heart rate.

**Results:** The ring recorded 71.5% of required days and the CGM 54.8%. Clinic weight fell in 7 of 8 by six months (median −8.8%; 95% CI −19.1 to 7.0). Resting heart rate increased in 11 of 12 (median +1.5 beats per minute [bpm]; 95% CI 0.7 to 7.3). Mean glucose decreased in all 8 with CGM data (median −10.9 mg/dL; 95% CI −16.9 to −1.2). Time in range 70 to 180 mg/dL fell in 7 of 8 and the Ultrahuman Metabolic score rose in 6 of 6, neither significantly after false discovery rate control. Ten of 11 reported adverse events, mostly nausea or vomiting. Among ring users, resting heart rate increased 1.7 bpm (95% CI 1.6 to 1.8) more than in controls over 90 days. Heart rate variability fell 1.8 ms (95% CI 1.6 to 2.1) more.

**Conclusion:** Smart-ring monitoring was feasible during initiation of GLP-1-based therapy. CGM monitoring was more limited by logistical barriers but showed a decrease in mean glucose. The ring-detected heart rate rise matched trial findings in the pilot and the larger real-world cohort.

## 1. Introduction

Medications that act on the glucagon-like peptide-1 (GLP-1) receptor are effective treatments for obesity. In adults without diabetes, semaglutide reduced total body weight by a mean of 14.9% over 68 weeks [1]. Tirzepatide, which also acts on the glucose-dependent insulinotropic polypeptide receptor, reduced total body weight by up to 20.9% over 72 weeks [2].

Beyond weight reduction, these medications have other physiological effects. They raise resting heart rate by 1 to 4 beats per minute (bpm) compared with placebo [3–6]. Over 24-hour monitoring, long-acting agents such as liraglutide and dulaglutide raised heart rate by 3 to 10 bpm at night as well as during the day [7]. In a crossover trial in 27 people with type 2 diabetes and coronary disease, liraglutide raised 24-hour heart rate by 8.1 bpm and lowered heart rate variability (HRV), as the standard deviation of beat-to-beat intervals, by 33.9 ms [8].

These medications also lower glucose in people without diabetes. In one trial, 84.1% of participants with prediabetes reached normoglycemia on semaglutide, against 47.8% on placebo [9]. Continuous glucose monitor (CGM) studies of these medications have enrolled people with type 2 diabetes, as in a substudy of 243 adults in a tirzepatide trial [10]. In people without diabetes who start these medications, CGM data come from a study of 24 adolescents with severe obesity [11]. In that study, time in the range of 70 to 140 mg/dL was below that of healthy peers before treatment (91.8% against 97.0%) and improved on liraglutide.

In practice, patients on GLP-1-based therapy are assessed at clinic visits. Continuous data on these physiological effects between visits are therefore limited, as are data on how such measures relate to weight change. In one study of 66 wearable users who started these medications, resting heart rate rose by 3.2 bpm and HRV fell by 6.2 ms over 12 weeks against matched controls [12]. That study tracked heart rate, HRV, activity and sleep, with a one-week baseline. Demonstrating that a wearable and a CGM can be used together in routine clinical care, from before the first dose, is a first step toward closing this gap.

This report has two parts. In a prospective clinical pilot, adults without diabetes wore a smart ring (Ultrahuman Ring) and a CGM from before their first dose to six months, during routine clinical care. Each participant served as their own control. We then retrospectively analyzed ring users who had logged the use and timing of these medications. We compared them with matched non-users to test the same heart rate changes in a larger group.

We tested three hypotheses. First, continuous ring and CGM monitoring is feasible through initiation and the first months of treatment. Second, continuous monitoring captures the expected rise in resting heart rate and fall in glucose in individual patients. Third, across a larger cohort of people on these medications, the heart rate change detected by the ring follows the timing and dose of the medication.

## 2. Methods

### 2.1 Clinical pilot: design and participants

This was a prospective, single-center, observational pilot study, reported together with a retrospective analysis of ring users (Figure 1). The pilot enrolled adults at Mayo Clinic in Arizona, United States. Participants wore a smart ring (Ultrahuman Ring; Ultrahuman Healthcare Pvt Ltd, Bengaluru, India) and a CGM.

**Figure 1.**
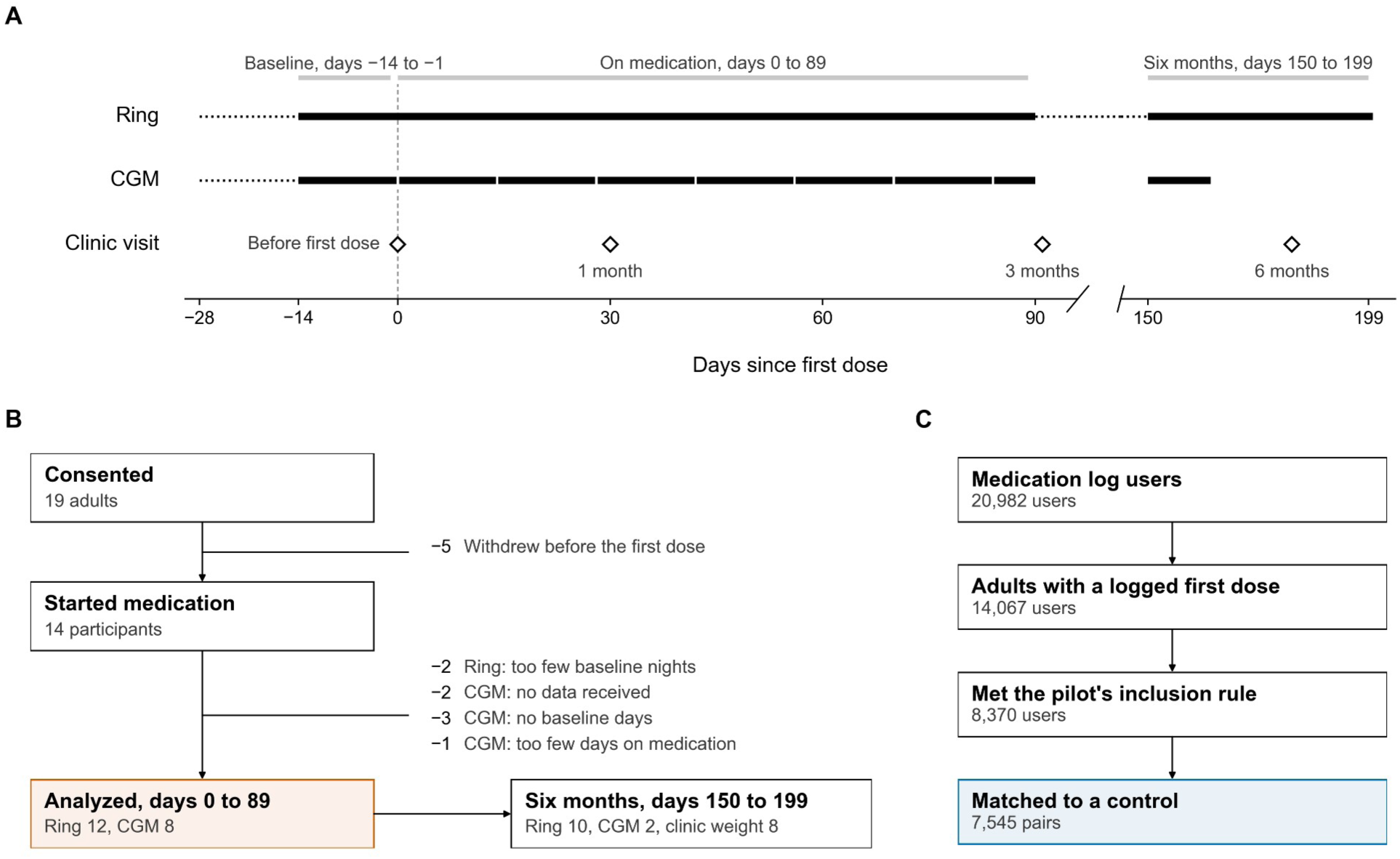
Study design and participant flow in the clinical pilot and the retrospective population analysis. (A) Pilot protocol, with day 0 the first dose. Solid lines are the analysis windows, named in the bars above the plot. Dotted lines are wear outside them: up to 4 weeks before the first dose and, for the ring, between days 90 and 150. Continuous glucose monitor (CGM) sensors lasted 14 days each, and white ticks mark sensor changes. Diamonds mark clinic visits. (B) Participants in the clinical pilot, with the reason each analysis lost participants. (C) Users in the retrospective, real-world population analysis, from those who used the app’s medication log to those matched to a control. Controls were matched on sex, age, time-zone region and, where known, body mass index and ring hardware, and on resting heart rate and heart rate variability before treatment.

Inclusion criteria were age over 18 years, overweight or obesity, no diabetes, and a prescription of semaglutide, liraglutide or tirzepatide from the participant’s clinician in routine care. The only exclusion criterion was inability or unwillingness to wear the devices. Participants were recruited from endocrinology and primary care clinics at Mayo Clinic in Arizona. The protocol set no dosing schedule. As an observational study, the pilot planned no intervention on the basis of data from the study devices. Device wear began in June 2025. First doses were administered between July 2025 and May 2026, and data were analyzed up to October 29, 2026.

Day 0 was the date of the first dose. Participants were asked to wear the ring day and night throughout. They wore CGM sensors, each lasting 14 days, for 2 to 4 weeks before the first dose, continuously for the first 90 days on medication, and for 14 days in the six-month window (days 150 to 199) (Supplement 1, Section S1). Participants were able to access their data in the Ultrahuman app, without any specific recommendations, and were able to share these data with their clinicians.

Clinic visits took place before the first dose and at one, three and six months. At each visit, clinical staff recorded medication doses, weight, laboratory values, demographics and comorbidities in a Research Electronic Data Capture (REDCap) database. Clinical staff measured weight on the clinic scale during routine in-person visits and recorded it in the electronic medical record. Adverse events were recorded as yes or no, with a symptom checklist.

### 2.2 Retrospective population cohort and matched controls

The retrospective analysis was planned after the pilot began and was not part of the pilot’s protocol. The population cohort comprised ring users who logged doses of semaglutide, tirzepatide or liraglutide in the app’s medication log, where users can also record their weight. All medication and weight entries were self-reported, and users were not contacted. Day 0 was defined as the date of the first valid logged dose, between January 1, 2025, and July 30, 2026. We included adults aged 18 to 90 years and excluded Ultrahuman staff accounts. As in the pilot, a user needed resting heart rate on at least 4 baseline nights and 10 nights on medication (Supplement 1, Section S4).

Each user in the population cohort was matched to one control, a ring user who had never set up the medication log. Controls came from a random sample of ring users. Each control had the same sex and time-zone region as its user and was within 3 years of age. Where known, controls also had the same ring hardware generation and a body mass index within 2.5 kg/m^2^. Where the user had at least 4 nights in days −42 to −15, the control’s resting heart rate and HRV over those days had to lie within 0.5 standard deviations of the user’s. Among eligible candidates, we chose the one nearest on age, body mass index, heart rate and HRV. Each control took its user’s first-dose date as day 0, so both were compared on the same calendar nights (Supplement 1, Section S5).

### 2.3 Ethics

The Mayo Clinic Institutional Review Board approved the pilot (approval 24-005446), and all participants gave informed consent. The population analysis used de-identified data under the Ultrahuman Terms of Use and Privacy Policy, and did not require ethics board approval (Ethics review).

### 2.4 Devices and measures

The protocol specified the Ultrahuman Ring AIR for the pilot. The ring recorded resting heart rate each night and steps each day. From each sleep record, it calculated total sleep time, a proprietary sleep score from 0 to 100 [13] and HRV. HRV was the root mean square of successive differences between heartbeats, computed over a proprietary window and averaged across the night’s sleep, in milliseconds (ms). A night counted as valid for the ring when the app marked its sleep record valid.

The Ultrahuman M1 platform recorded glucose from Abbott FreeStyle Libre sensors, with a reading every 5 minutes. A day counted as valid for CGM analysis when its readings covered at least 16 hours (Supplement 1, Section S2). The Ultrahuman Metabolic score is the M1 platform’s proprietary daily score, from 0 to 100. It is built from mean glucose, glucose variability and time in the platform’s target range of 70 to 110 mg/dL [14].

Wearable measures shift with the time of year [15]. To account for this shift, each night’s value was expressed as its difference from the mean of a reference panel on the same date, in the same time-zone region. The panel was a random sample of ring users who had never set up the medication log (Supplement 1, Section S3). In the pilot, the correction was applied to HRV, total sleep time and sleep score. In the population cohort, it was applied to users and controls alike.

### 2.5 Outcomes

The pilot’s endpoints were those named in its protocol. The primary endpoints were change in clinic-recorded weight, glucose time in range (70 to 180 mg/dL), and the Metabolic score. Change in weight was a primary endpoint because a key aim of the study was to correlate device-measured physiological parameters with change in weight. Secondary endpoints were time below 70 and above 180 mg/dL, sleep score, total sleep time, sleep onset and end, time awake during sleep, and daily steps. Mean glucose, resting heart rate and HRV were also prespecified. Other measures were exploratory, including time in the 70 to 110 mg/dL range, close to the normal fasting glucose range [16]. Changes in time in range are in percentage points, the difference between two percentages.

Feasibility was the share of required days with a valid ring night, and the share with a valid CGM day. Required days were the 14 days before the first dose, the first 90 days on medication and 14 days in the six-month window. In the retrospective analysis, the outcomes were the changes in resting heart rate and HRV over the same windows.

### 2.6 Statistical analysis

For each measure, a participant’s change was the mean over days 0 to 89 minus the mean over days −14 to −1. This 14-day baseline is the CGM wear recommended for glucose summaries [17]. A participant entered a measure’s analysis with at least 4 baseline days and 10 days on medication. Clinic weight change was the percent change in total body weight from the pre-medication visit to each later visit.

We summarized each change as a median with an exact confidence interval (CI) from order statistics, which covers at least 95%, and counted the participants moving in each direction. The protocol planned a descriptive analysis. For this report, we added an exact sign test for each endpoint the protocol named, with zero changes excluded [18]. Each test has a p-value and a q-value, which controls the false discovery rate within its endpoint family [19]. These tests are hypothesis-generating. Measures the protocol did not name are reported without p-values.

Pilot analyses were complete case, with no imputation. Sensitivity analyses varied the baseline length, panel correction, data rules and false discovery rate family, and excluded the two participants still taking an obesity medication (Supplement 1, Section S7).

In the retrospective analysis, the estimate for each matched pair was the user’s change minus the control’s change [20]. We summarized it as a median with a 95% bootstrap CI over 1,000 resamples of pairs.

We then tested in three ways whether heart rate followed the timing and dose of the medication, and summarized each as a mean with a 95% CI. First, we traced the difference between users and controls week by week, from 10 weeks before to 26 weeks after the first dose. Weeks −10 to −7 fall before the matching window and served as a check on the match. Second, semaglutide and tirzepatide are injected weekly and peak in the blood 1 to 3 days later [3,4], so we looked for a rhythm within each dosing week. We compared resting heart rate on the third night after each dose with the night before the dose (Supplement 1, Section S10). Third, we compared the change in resting heart rate in the week after a dose increase with that in the week after an unchanged dose. A dose increase was a logged dose higher than the one before it.

As a negative control, we moved day 0 to 45 days before the first dose. We compared the 45 days after this false first dose, all before any medication, with the 14 days before it. A sensitivity analysis restricted HRV to the earlier part of the study period (Supplement 1, Section S3). Subgroups were drug, sex and body mass index band, and further sensitivity analyses are in Supplement 1, Section S11.

Self-logged weight was summarized descriptively, as was glucose in the few users who also wore a CGM (Supplement 1, Section S10). An exploratory analysis related each user’s heart rate change to the change in self-logged weight by rank correlation (Supplement 1, Section S13). Population results are estimates with 95% CIs and no p-values.

Clinical staff at Mayo Clinic entered the clinical data, and the analyses were run at Ultrahuman on de-identified data. The protocol set a target accrual of 20 participants for the pilot (Supplement 1, Section S1). Analyses used Python 3.12 with pandas 3.0.1, NumPy 2.4.3, SciPy 1.17.1 and statsmodels 0.14.6. Analysis code was written with the assistance of Claude Opus 5.5 (Anthropic) and reviewed by the authors.

## 3. Results

### 3.1 Pilot participants

Of 19 adults who consented, 5 withdrew before the first dose, primarily because insurance denied the prescription, and 14 started medication (Figure 1). Participants had a median age of 38.9 years (range 23.7 to 68.6), 10 (71%) were women, and the median body mass index was 36.9 kg/m^2^ (interquartile range 34.5 to 42.1) (Table 1).

**Table 1.** Baseline characteristics of the clinical pilot and the population cohort.

| **Characteristic** | **Clinical pilot** | **Population cohort** |
|---|---|---|
| Participants, n | 14 | 8,370 |
| Age, years, median (range or IQR) | 38.9 (23.7 to 68.6) | 33 (28 to 42) |
| Women, n (%) | 10 (71) | 6,709 (80.2) |
| Men, n (%) | 4 (29) | 1,472 (17.6) |
| Sex not recorded or other, n (%) | 0 | 189 (2.3) |
| Race, n |  | Not available |
| White | 9 |  |
| Black | 1 |  |
| American Indian or Alaska Native | 1 |  |
| Other | 2 |  |
| Prefer not to say | 1 |  |
| Ethnicity, n |  | Not available |
| Hispanic | 3 |  |
| Non-Hispanic | 9 |  |
| Prefer not to say | 2 |  |
| Body mass index, kg/m<sup>2</sup>, median (IQR) | 36.9 (34.5 to 42.1) | 29.2 (25.6 to 33.9); n = 7,887<sup>a</sup> |
| Weight at enrollment, kg, median (IQR) | 101.5 (95.5 to 118.0) | 81.6 (median only)<sup>a</sup> |
| Comorbidities, n |  | Not available |
| Depression or anxiety | 7 |  |
| Hyperlipidemia | 5 |  |
| Prediabetes | 4 |  |
| Fatty liver disease | 4 |  |
| Hypertension | 3 |  |
| Obstructive sleep apnea | 3 |  |
| Chronic kidney disease | 1 |  |
| Hypothyroidism | 1 |  |
| Polycystic ovary syndrome | 1 |  |
| Other | 2 |  |
| No known medical illness | 1 |  |
| Prior obesity medication, n | 4 | Not available |
| Medication, n (%) |  |  |
| Tirzepatide | 11 (79) | 5,340 (63.8) |
| Semaglutide | 1 (7) | 2,973 (35.5) |
| Liraglutide | 2 (14) | 57 (0.7) |
| Starting dose, n | tirzepatide 2.5 mg in 10; tirzepatide 5 mg in 1; liraglutide 0.6 mg in 2; semaglutide 0.3 mg in 1<sup>b</sup> | Not analyzed |
| Medication log begun within 7 days of the first dose, n (%)<sup>c</sup> | Not applicable | 2,806 (33.5) |
| Resting heart rate, bpm, median (IQR)<sup>d</sup> | 58.2 (55.3 to 62.2); n = 12 | 61.9 (56.7 to 67.3) |
| Mean glucose, mg/dL, median (IQR)<sup>d</sup> | 101.3 (96.1 to 106.7); n = 8 | Not reported |
| Glycated hemoglobin, %, median (range) | 5.8 (5.0 to 6.3); n = 8 | Not available |

Notes: Clinical pilot values come from the clinic record (Research Electronic Data Capture, REDCap); age and sex as recorded there. Population values are self-reported in the app, for users analyzed for resting heart rate. Age is a median with range (pilot) or interquartile range (IQR, population). Not available: not in the data used for this analysis. bpm, beats per minute.
<sup>a</sup> From the starting weight entered in the medication log, with the profile height for body mass index.
<sup>b</sup> The semaglutide starting dose is recorded as 0.3 mg in a one-decimal field.
<sup>c</sup> Computed from the date the user set up the medication log and the date of the first logged dose. Users were not contacted.
<sup>d</sup> Mean over days −14 to −1: resting heart rate in participants with analyzable ring data, glucose in those with analyzable continuous glucose monitoring.

### 3.2 Feasibility

The ring captured 71.5% of required days (1,181 of 1,652) and the CGM 54.8% (905 of 1,652). The median participant had 80.5% of required days from the ring and 66.5% from the CGM. Nine of 14 participants wore the ring on at least three quarters of their required days, and three on fewer than half (Supplement 1, Figure S1A). Coverage in the 90 days on medication was close to baseline for both devices and fell at six months, more for the CGM (Figure 2A; Supplement 1, Section S6).

**Figure 2.**
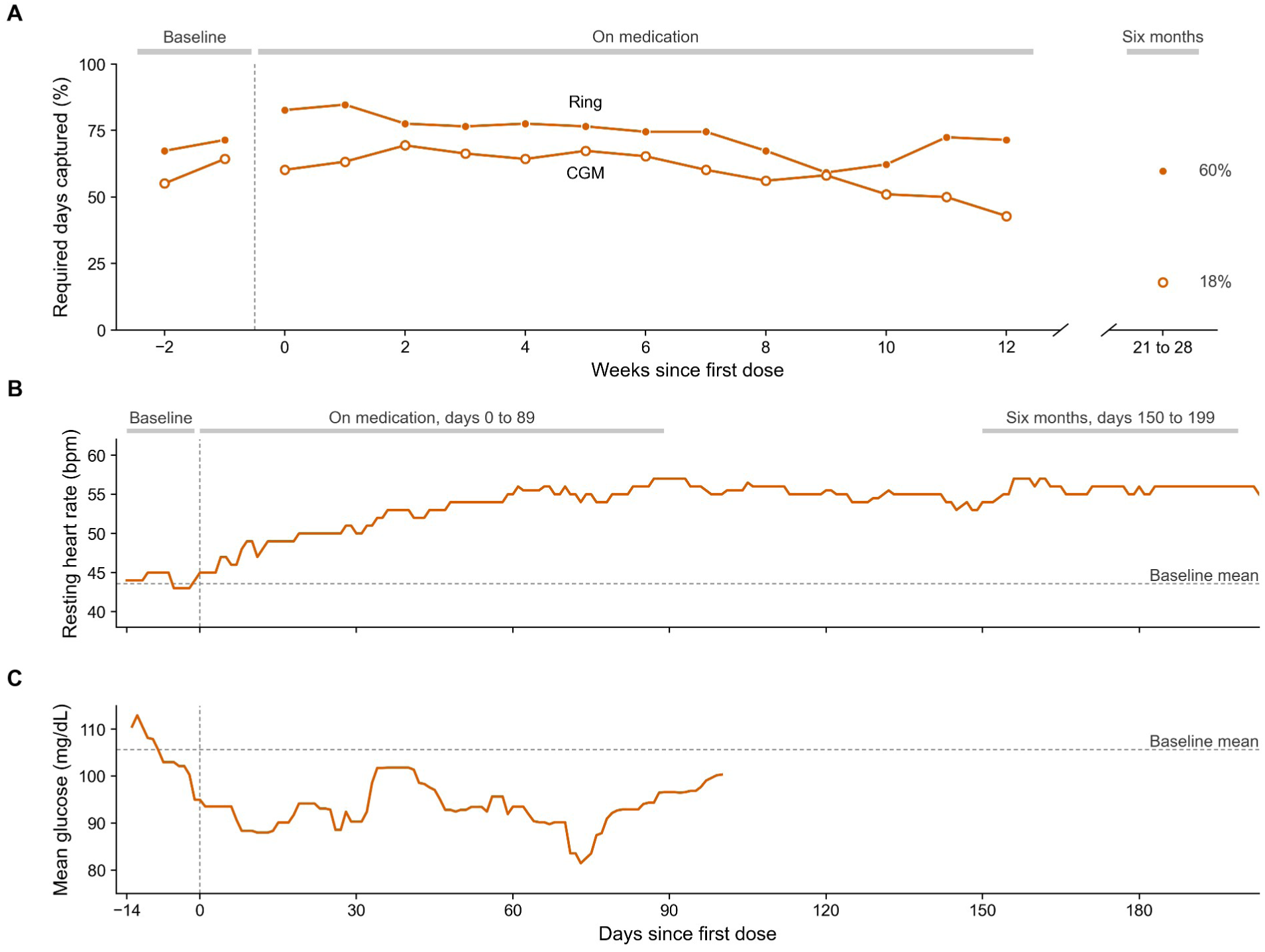
Data completeness in the clinical pilot and the most complete participant record. (A) Share of required days captured by the ring (filled circles) and the continuous glucose monitor (CGM; open circles) across 14 participants. Points are weeks of the baseline and of the 90 days on medication, and the 14 required days of the six-month window. (B) One participant’s nightly resting heart rate, as a 7-night rolling median. (C) The same participant’s daily mean glucose, as a 7-day rolling median. In B and C, the dashed line is the participant’s baseline mean (days −14 to −1). The participant was chosen by a fixed rule (Supplement 1, Section S8). bpm, beats per minute.

Analyzable data came from 12 participants for the ring and 8 for the CGM over the first 90 days, and from 10 and 2 at six months (Figure 1B). Most lost CGM days had logistical causes, such as sensor accounts not connected at enrollment and interruptions in data transfer. Rings also had to be replaced during the study, in one case because the ring no longer fit after weight reduction.

Figure 2B and C show the most complete participant record, chosen by a fixed rule (Supplement 1, Section S8). Resting heart rate rose within two weeks of the first dose and stayed above its baseline level through six months, the largest rise in the pilot. Daily mean glucose ran below its baseline level on nearly every day on medication.

### 3.3 Changes on medication in the pilot

Clinic weight was analyzable for 8 of 14 participants. It fell in 7 of 8 by three months (median −6.3%; 95% CI −7.7 to 2.6) and by six months (median −8.8%; 95% CI −19.1 to 7.0; sign test p = 0.070) (Figure 3A). Glucose time in range (70 to 180 mg/dL) fell in 7 of 8 participants (median −2.0 percentage points; 95% CI −6.9 to 1.4; p = 0.070). The Ultrahuman Metabolic score rose in all 6 participants with enough valid score days (median +10.3; 95% CI 0.8 to 18.6; p = 0.031) (Figure 3C; Supplement 1, Figure S2). After false discovery rate control, q was 0.070 for each of these three primary endpoints. Time in the tighter range of 70 to 110 mg/dL is a component of the Metabolic score [14] and was an exploratory measure. It rose in 5 of 8 (median +13.6 points; 95% CI −3.4 to 27.2) (Figure 3B).

**Figure 3.**
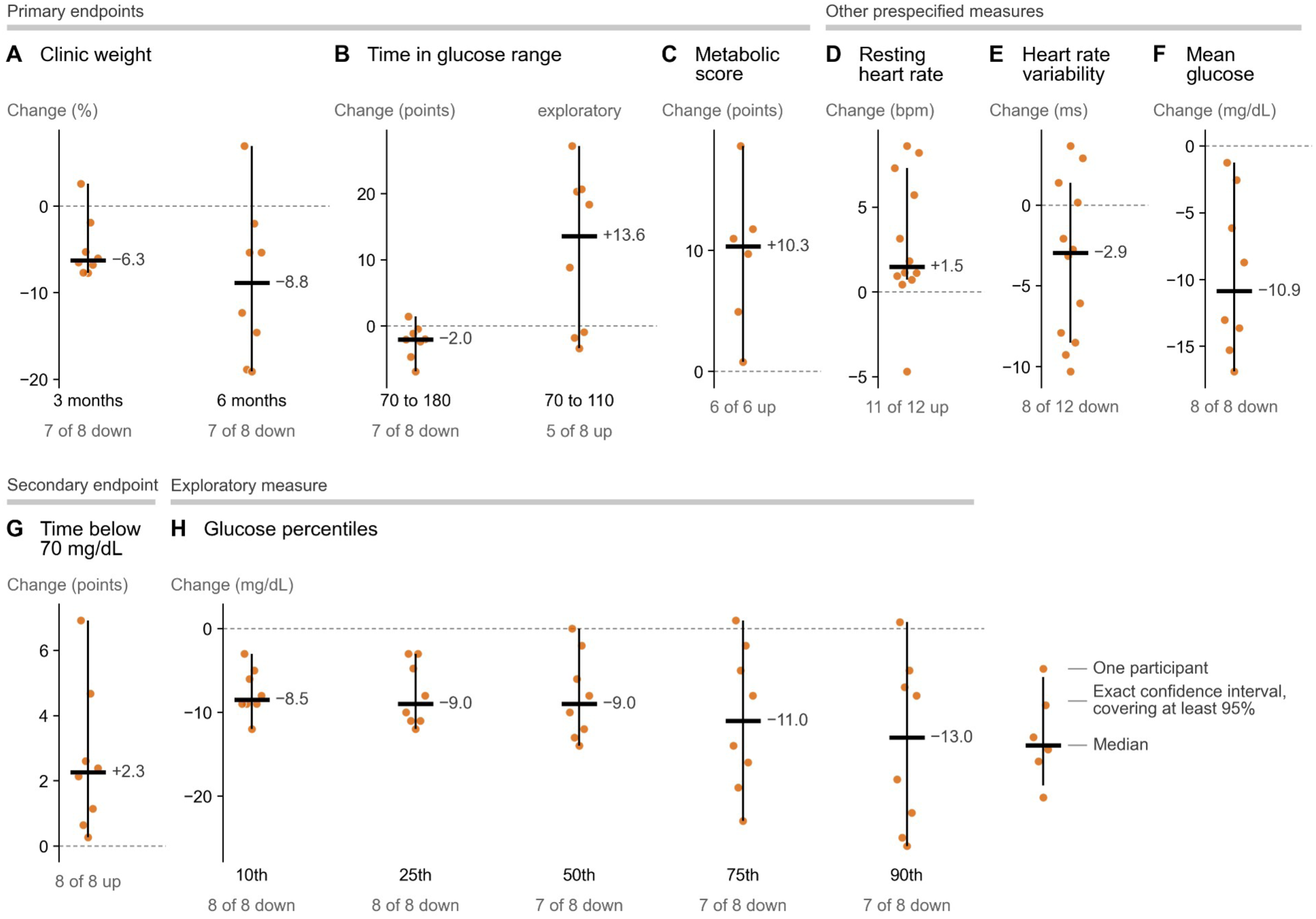
Change from baseline to medication for each endpoint in the clinical pilot. Bars above the panels group the endpoints: primary, other prespecified, secondary and exploratory. Dots are participants’ changes from baseline (days −14 to −1) to days 0 to 89; for weight, from the pre-medication visit to three and six months. Black marks are medians with exact confidence intervals covering at least 95%, and counts give the participants who changed in the direction of the median. (A) Clinic weight. (B) Time in range 70 to 180 mg/dL and, as an exploratory measure, 70 to 110 mg/dL, in percentage points. (C) Ultrahuman Metabolic score. (D) Resting heart rate. (E) Heart rate variability (HRV), relative to the reference panel. (F) Mean glucose. (G) Time below 70 mg/dL, in percentage points. (H) The 10th to 90th percentiles of each participant’s glucose readings. bpm, beats per minute.

Of the other prespecified measures, resting heart rate rose in 11 of 12 participants (median +1.5 bpm; 95% CI 0.7 to 7.3; p = 0.006; q = 0.012) (Figure 3D). HRV fell in 8 of 12 (median −2.9 ms; 95% CI −8.5 to 1.4; p = 0.39; q = 0.39) (Figure 3E). Mean glucose fell in all 8 participants with CGM data (median −10.9 mg/dL; 95% CI −16.9 to −1.2; p = 0.008; q = 0.012) (Figure 3F).

Of the secondary endpoints, time below 70 mg/dL rose in 8 of 8 (median +2.3 points; 95% CI 0.3 to 6.9; p = 0.008; q = 0.063) (Figure 3G). Of all readings below 70 mg/dL, 40.7% fell between midnight and 6 a.m. Time below 54 mg/dL, an exploratory measure, changed by a median of +0.1 points (95% CI −0.3 to 0.8). Time above 180 mg/dL did not change (median 0.0 points; 95% CI −2.1 to 0.2). Sleep and activity showed no consistent change (Supplement 1, Section S7). Daily steps fell in 7 of 12 participants (median −966 steps; 95% CI −1,738 to 1,355) (Supplement 1, Figure S3).

In exploratory analyses, glucose fell across its whole distribution, from the 10th to the 90th percentile of readings (Figure 3H; Supplement 1, Section S7). Six of the 8 participants with a glycated hemoglobin (HbA1c) before the first dose had values of 5.7% to 6.4%, the American Diabetes Association’s prediabetes range [21]. Four of them had a repeat HbA1c during follow-up, and in 3 it was below 5.7%.

Each main result kept its direction in the sensitivity analyses, and resting heart rate did not drift upward before the first dose (Supplement 1, Section S7; Figure S4).

The adverse event question was answered for 11 participants. Ten of them reported adverse events at one or more visits, most often nausea or vomiting (Supplement 1, Section S9).

### 3.4 Retrospective population analysis

In the population cohort, 8,370 users met the inclusion rule: 63.8% took tirzepatide, 35.5% semaglutide and 0.7% liraglutide (Table 1). Their median age was 33 years (interquartile range 28 to 42), and 80.2% were women. Their median body mass index was 29.2 kg/m^2^ (interquartile range 25.6 to 33.9), lower than the pilot’s 36.9 kg/m^2^. Of these users, 7,545 (90.1%) were matched to a control. Every standardized difference between users and controls was below 0.1 (Supplement 1, Section S5).

Resting heart rate rose more in users than in their matched controls from the first week of medication (Figure 4A). Over days 0 to 89, the median difference was 1.7 bpm (95% CI 1.6 to 1.8). In week 0, the weekly mean difference was 1.2 bpm (95% CI 1.0 to 1.3). Over days 150 to 199, the median difference was 2.0 bpm (95% CI 1.8 to 2.2).

**Figure 4.**
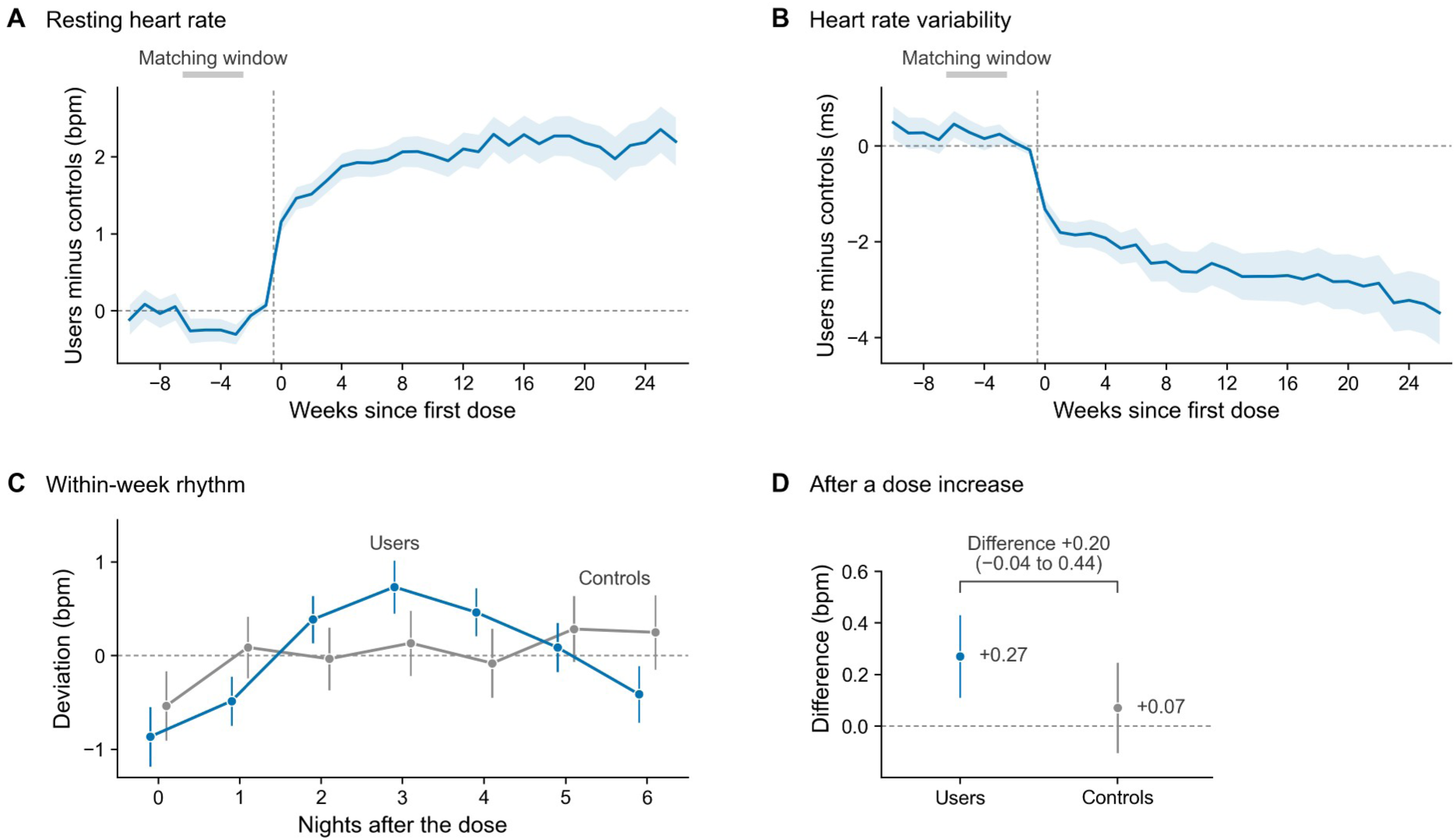
Resting heart rate and heart rate variability (HRV) in users relative to matched controls in the retrospective population cohort. (A) Weekly mean difference between users and matched controls in the change of resting heart rate from days −14 to −1 (line), with its 95% confidence interval (band). The bar above the plot marks the matching window (days −42 to −15). (B) The same for HRV. (C) Resting heart rate on each night after a logged dose, as the deviation from that dosing week’s mean, in users and controls on the same calendar nights; night 0 ends on the morning of the dose. Means with 95% confidence intervals, uncorrected. (D) Change in resting heart rate after a dose increase minus that after an unchanged dose. A, B and D are relative to the reference panel. bpm, beats per minute.

HRV fell 1.8 ms (95% CI 1.6 to 2.1) more in users than in controls over days 0 to 89 (7,538 pairs; Figure 4B). Restricted to the earlier part of the study period, the difference over days 0 to 89 was 1.4 ms (95% CI 1.0 to 1.8; 2,289 pairs).

Before treatment, users and their matched controls had similar resting heart rates. In weeks −10 to −7, before the matching window, the difference was 0.02 bpm (95% CI −0.12 to 0.17). With the false first dose 45 days early, the difference was −0.15 bpm (95% CI −0.30 to −0.03). This is about a tenth of the difference on medication, in the opposite direction (Supplement 1, Section S12).

We next asked whether the ring followed each weekly dose. In users, resting heart rate rose by a mean of 1.56 bpm (95% CI 1.09 to 2.02) from the night before a dose to the third night after it (Figure 4C). Controls on the same calendar nights showed a rise of 0.83 bpm (95% CI 0.23 to 1.42), a difference of 0.73 bpm (95% CI −0.03 to 1.48). Users’ steps showed no such rhythm (Supplement 1, Figure S5).

Heart rate also rose more in the week after a dose increase than in the week after an unchanged dose. In users, it rose 0.27 bpm (95% CI 0.11 to 0.43) more (Figure 4D). In controls on the same dates, the figure was 0.07 bpm (95% CI −0.10 to 0.25), a difference of 0.20 bpm (95% CI −0.04 to 0.44).

The heart rate difference held for each drug and both sexes (Supplement 1, Figure S6). It did not depend on the reference panel correction (Supplement 1, Section S11; Figure S9). It was smaller in the 442 pairs with a body mass index of 40 kg/m^2^ or more (0.96 bpm; 95% CI 0.53 to 1.48), and unchanged when pairs were reweighted to every user analyzed (Supplement 1, Figure S10).

Users who began the medication log by 14 days after their first dose reduced their self-logged weight by a median 5.7% (95% CI 5.4 to 6.0) by three months (n = 1,684; Supplement 1, Figure S7). In an exploratory analysis, users whose resting heart rate rose more lost more self-logged weight (rank correlation −0.15; 95% CI −0.21 to −0.10; n = 1,369; Supplement 1, Section S13).

## 4. Discussion

In this pilot of adults starting GLP-1-based therapy in routine care, the smart ring captured 71.5% of required days. Continuous ring monitoring was therefore feasible through the start of treatment. CGM monitoring was more limited by logistical barriers, which left stretches without glucose data. In participants with analyzable data, the devices captured the expected rise in resting heart rate and fall in glucose, alongside clinic weight reduction. In ring users who had logged these medications on their own, the same heart rate rise appeared against matched controls. Outside any study, 14,067 adult ring users had logged a first dose in the app, so some patients already track their treatment with a wearable.

With 6 to 8 participants each, none of the three primary endpoints was significant after false discovery rate control. Resting heart rate and mean glucose were prespecified but not primary. Both changed in the expected direction and were nominally significant.

The population cohort’s 1.7 bpm difference from controls lies within the 1 to 4 bpm range reported against placebo [3–5]. A meta-analysis of trials in people without diabetes reported a difference of 3.47 bpm (95% CI 2.65 to 4.29) [6]. The difference emerged from the first dose, which fits a medication effect. HRV fell 1.8 ms more in users than in controls, in the direction reported for liraglutide in a trial [8]. A smaller wearable study found larger changes against matched controls, 3.2 bpm and 6.2 ms over 12 weeks [12]. Its participants lost 10.0% of their weight in 12 weeks, against a median 5.7% of self-logged weight at three months here.

For a clinic, the ring shows a known effect of these medications, a small rise in heart rate, between visits. This is an average across patients, not a sign that treatment is working in an individual. The pilot was too small to correlate device measures with weight change. In the population cohort, the link between heart rate rise and self-logged weight reduction was too weak to predict an individual’s response. In adults with cardiovascular disease and overweight or obesity, semaglutide reduced cardiovascular events while raising heart rate [3,22].

In people without diabetes, mean glucose showed the response better than time in range 70 to 180 mg/dL. Mean glucose in healthy adults without diabetes is about 99 mg/dL [23], so time in range 70 to 180 mg/dL starts near its ceiling. In an earlier cohort of adults without diabetes, people with prediabetes spent less time in the tighter range of 70 to 110 mg/dL than people with normal glucose [14]. Their time in range 70 to 180 mg/dL did not differ. These exploratory findings suggest that mean glucose or a narrower range may be more informative in future studies of people without diabetes.

Time below 70 mg/dL rose on medication, and its clinical significance is uncertain. Time below 54 mg/dL, the lower threshold in consensus CGM targets [17], changed by a median of 0.1 points. In people without diabetes, CGM readings in the low range can reflect sensor error, including pressure on the sensor during sleep [24]. Two fifths of the low readings here were recorded between midnight and 6 a.m.

Dose timing was a weaker signal. Users’ heart rate peaked on the third night after a dose, within the 1 to 3 days the labels give for peak drug concentration [3,4]. On the same calendar nights, controls showed about half that rise, which suggests that a weekday effect explains part of it. Neither this nor the dose response supports reading dose timing from one patient’s ring, and both need further validation (Supplement 1, Section S12). Sleep and activity changed little in either cohort (Supplement 1, Tables S5 and S10).

## 5. Strengths and limitations

Each participant served as their own control, with a baseline recorded before the first dose. In the population cohort, controls were matched to users on heart rate and HRV before treatment and compared on the same calendar nights. Before the first dose, the two groups therefore differed by about 0.3 bpm or less in resting heart rate, and they shared seasonal changes.

The clinical pilot was small, from one center, and had no external control group. The 14-day baseline and the 90 days on medication were relatively short. Changes over such windows can come from season or behavior as well as from the medication, so the pilot’s changes alone cannot be attributed solely to the medication. The matched population analysis addresses this for heart rate and HRV only. Most pilot participants were women, and the pilot was too small to analyze by sex. Two participants were still taking an obesity medication at enrollment, with no washout period. Without them, the median weight reduction at six months was 13.4% (Supplement 1, Section S7).

Device wear and data capture were incomplete. Glucose results were available for 8 of 14 participants, and coverage fell at six months, so the glucose results may not represent every participant. These gaps can inform future studies of wearables and CGMs. Such studies should connect sensor accounts at enrollment, schedule late wear windows in advance and plan for ring resizing as weight falls. This study did not compare ring heart rate and HRV with a reference standard such as an electrocardiogram. The analyses therefore rest on within-person change, which a fixed device offset does not affect.

In the population cohort, exposure and weight were self-logged and open to reporting bias, and diabetes status was not recorded (Supplement 1, Section S4). Some controls may take these medications without logging them, and some users may have started before their first logged dose. Either would reduce the estimated differences, so the true heart rate difference may be larger than 1.7 bpm. The population cohort was young (median age 33 years) and 80.2% women. Weight, heart rate and hormone concentrations vary with reproductive stage. The results may therefore not be generalizable to men or to older adults. The matched population was leaner than the pilot, and the heart rate difference was smaller at a body mass index of 40 kg/m^2^ or more. The population estimate may therefore overstate the rise in patients with severe obesity.

## 6. Conclusion

A smart ring and a CGM captured physiological changes during initiation of GLP-1-based therapy in routine care, although CGM completeness was limited by logistical barriers. Mean glucose fell in pilot participants without diabetes. The ring-detected rise in resting heart rate was consistent with trial findings and with a large real-world cohort of matched ring users. Clinically, a ring can show this known effect between clinic visits. Future studies should test whether continuous measures relate to weight change.

- Resting heart rate increased by about 1 to 2 bpm on average from the first week of treatment, and the ring detected the rise between clinic visits.
- In the pilot participants, all without diabetes, mean glucose was more informative than time in range 70 to 180 mg/dL.
- Most lost CGM days had logistical causes, such as sensor accounts not connected at enrollment.

## Supporting information

Supplement 1: methods and results detail, supplementary figures and tables

Supplement 2: STROBE checklist

## Author contributions

Aditi Shanmugam: Data curation, Formal analysis, Investigation, Software, Writing – review & editing. Aditi Kumar: Conceptualization, Methodology, Investigation, Writing – review & editing. FNU Murlidhar: Conceptualization, Methodology, Investigation. Nihav Dhawale: Formal analysis, Writing – review & editing. Debasrija Mondal: Methodology, Writing – review & editing. Bhuvan Srinivasan: Conceptualization, Resources. Aditi Bhattacharya: Conceptualization, Project administration, Writing – review & editing. Stephanie Zawada: Formal analysis, Writing – review & editing. Rahul Pannala: Conceptualization, Methodology, Investigation, Supervision, Writing – review & editing. Vinayak Narasimhan: Conceptualization, Methodology, Formal analysis, Visualization, Project administration, Supervision, Writing – original draft, Writing – review & editing. Aditi Shanmugam and Aditi Kumar contributed equally.

## Ethics review

The Mayo Clinic Institutional Review Board approved the pilot (approval 24-005446), and the study followed the Declaration of Helsinki. All participants gave informed consent. Mayo Clinic shared the clinical data with the analysts in de-identified form. The population analysis was a retrospective, observational study of de-identified data from Ultrahuman ring and CGM users. It adhered to the Ultrahuman Terms of Use and Privacy Policy, which allow the analysis of de-identified, aggregated data for research. Users consented through the onboarding process and their continued use of the product, and they may withdraw that consent at any time. The analysis was observational, with no intervention and no contact with users, and used only data that were de-identified before analysis. Institutional ethics board approval and written informed consent for the population analysis were therefore not required.

## Declaration of generative AI and AI-assisted technologies in the manuscript preparation process

During the preparation of this work, the authors used Claude (Anthropic) to organize content and improve language and readability. After using this tool, the authors reviewed and edited the content as needed and take full responsibility for the content of the published article.

## Acknowledgements

We thank the participants, and Jordan Harrison and Favy Trujillo of Mayo Clinic for coordinating the study.

## Data availability

The clinical data were collected at Mayo Clinic, reside on its institutional network and are governed by its institutional privacy policies. The population data are company data and are not publicly available. Analysis code is available from the corresponding author on request, including to editors and reviewers during peer review.

## Supplements

Supplement 1. Methods and results detail, supplementary figures S1 to S11 and supplementary tables.

Supplement 2. STROBE checklist.

