## Supplement 1: methods and results detail, supplementary figures and tables for "Smart ring and continuous glucose monitoring during initiation of GLP-1-based therapy: a prospective clinical pilot and a retrospective matched analysis of 7,545 ring users"

Methods and results detail. Abbreviations are defined at first use and again in each table note and figure legend.

#### S1. Protocol and deviations

The protocol (Mayo Clinic approval 24-005446, version updated April 2025) set a target accrual of 20. It specified 2 to 4 weeks of device wear before the first dose, 90 days of continuous monitoring on medication, and 14-day windows at six and twelve months. Participants received the devices by mail, with videos showing how to apply the sensor and charge the ring.

We analyzed days −14 to −1 as the primary baseline, because most participants wore one 14-day continuous glucose monitor (CGM) sensor before the first dose. Days −28 to −1, the protocol's upper limit, form a sensitivity analysis (Section S7). The six-month window used any days from 150 to 199, with at least 3 valid days. By the data cutoff of October 29, 2026, no participant had completed a twelve-month window, so this report ends at six months. The protocol's analysis plan was descriptive. The sign tests and false discovery rate q-values for its endpoints were added for this report. The retrospective population analysis (Sections S3 to S5 and S10 to S13) was planned after the pilot began and is not part of this protocol.

#### S2. Devices, measures and the glucose record

The protocol specified the Ultrahuman Ring AIR for the pilot. The ring carries a photoplethysmography sensor, an accelerometer and a skin temperature sensor. Its sleep, heart rate, heart rate variability (HRV) and step measures are derived from these signals, and the analysis used the ring's nightly and daily summaries. The ring recorded one sleep record a night, dated by the morning it ended, and one movement record a day. In the pilot, resting heart rate is the ring's nightly resting heart rate, in beats per minute (bpm), valid from 30 to 120. Overnight heart rate is the mean heart rate during the sleep record. HRV is the root mean square of successive differences between heartbeats (RMSSD), in ms, valid from 5 to 250. The ring computes it over a proprietary window and averages it across the sleep record.

Total sleep time is light, deep and rapid eye movement sleep, valid from 60 to 960 min. Time in bed is the span of the sleep record. Steps are daily totals, valid from 1 to 60,000, with zero treated as non-wear. Clinic weight is the weight recorded at each scheduled visit.

The sleep score is the ring's proprietary nightly composite, from 0 to 100, with higher values for better sleep. Its contributors are sleep duration, efficiency and stages, the number of awakenings, the consistency of sleep timing with preceding nights, sleeping heart rate, skin temperature and movement during sleep.

Time in range, time below and time above are the percentages of a valid day's readings in each band. Overnight glucose uses readings from midnight to 6 a.m. local time. The Metabolic score is the M1 app's proprietary daily composite, from 0 to 100, with higher values for better glucose regulation. It is computed from the glucose coefficient of variation, mean glucose and time in the target range of 70 to 110 mg/dL (Chaudhry et al., Sci Rep 2024). We used it on days the app marked valid.

Glucose came from Abbott FreeStyle Libre sensors through the Ultrahuman M1 app, with readings stored every 5 minutes. Where the app's record was incomplete, readings came from the sensor maker's own data export, with duplicates removed. A CGM day was valid when its readings covered at least 16 local hours.

#### S3. Calendar reference panel

Wearable measures such as resting heart rate shift with the time of year for all wearers. Each night was therefore expressed relative to a fixed reference panel. The panel is a fixed random sample of ring users who never used the medication log and were not staff. Membership has no restriction on age, sex or body mass index. It is restricted to those with a valid value in every calendar month from January 2025 to September 2026, which left 1,753 to 1,922 members, depending on the measure.

For each measure, time-zone region and night, we computed the panel's mean. Cells with fewer than 20 members fell back to the mean over all regions. A corrected value is the night's value minus the panel mean for that night and region. A ratio version, the value divided by the panel mean, is a sensitivity analysis.

The population HRV estimate uses all users and nights. A sensitivity analysis restricted it to first doses and nights in the earlier part of the study period (Table S10). Population analyses in uncorrected values used nights before July 22, 2026, as set in the analysis plan.

#### S4. Population cohort

The population cohort comes from ring users who set up the app's medication log and logged doses. When setting up the log, a user enters the medication, the current dose, the date treatment started, a starting weight and height. Each later entry holds a dose with its date, or a weight with its date. All entries are self-reported, and no user was contacted for this analysis. A dose was valid when it was above zero and one of its drug's marketed strengths. The drug was the one named in the log or, where none was named, the one matching the logged dose strengths. Users whose first logged dose was a year or more before they set up the log were dropped. Deleted and staff accounts were excluded.

Of the 8,370 users analyzed for resting heart rate, 3,844 (45.9%) logged a formulation approved for obesity. A further 4,468 (53.4%) logged a formulation approved for type 2 diabetes. For the other 58, of whom 57 logged liraglutide, the formulation was not classified.

Population valid ranges were 180 to 840 min for total sleep time; other ranges match Section S2. Body mass index used the starting weight entered in the log for users and the weight in the app profile for controls. The population six-month estimate required at least 10 nights in days 150 to 199, the on-medication rule, where the pilot required 3 valid days. Table S1 gives the steps from medication log users to matched users.

**Table S1.** Population cohort, from medication log users to matched users.

| Step | Users |
| --- | --- |
| Medication log users, deleted and staff accounts excluded | 20,982 |
| A valid first dose | 15,184 |
| First dose from January 1, 2025, to July 30, 2026 | 14,149 |
| Aged 18 to 90 | 14,067 |
| At least 4 of 14 baseline nights and 10 of 90 on-medication nights of resting heart rate | 8,370 |
| Matched to a control | 7,545 |

#### S5. Matched control group

Controls came from a random sample of ring users outside the reference panel. Each user received at most one control, and no control was used twice. Matches were exact on sex, time-zone region, calendar dates and, where known, ring hardware generation. They were within 3 years of age, 2.5 $kg/m^2$ of body mass index where known, and 0.5 standard deviations of the user's resting heart rate and HRV over days −42 to −15.

Among eligible candidates, the one nearest on age, body mass index, heart rate and HRV was chosen, and users with the fewest candidates were matched first. The 585 matched users with fewer than 4 nights in days −42 to −15 were matched on profile and calendar only. Of 8,370 users, 7,545 (90.1%) were matched. The estimate for each pair was the user's change minus the control's change, summarized as a median with a 95% bootstrap confidence interval (CI) from 1,000 resamples of pairs. Table S2 gives the balance after matching, and Table S3 compares matched users with those left unmatched.

**Table S2.** Balance between 7,545 users and their matched controls. Standardized difference is the difference in means divided by the pooled standard deviation. HRV, heart rate variability.

| Variable | Standardized difference |
| --- | --- |
| Age | +0.005 |
| Body mass index | +0.046 |
| Resting heart rate, days −14 to −1 | +0.083 |
| Overnight heart rate, days −14 to −1 | +0.094 |
| HRV, days −14 to −1 | −0.043 |
| Total sleep time, days −14 to −1 | +0.048 |
| Sleep score, days −14 to −1 | +0.053 |
| Steps, days −14 to −1 | −0.071 |
| Resting heart rate, days −42 to −15 | +0.041 |
| HRV, days −42 to −15 | −0.022 |

**Table S3.** Users who were matched and users left unmatched. Resting heart rate is the mean over days −14 to −1; bpm, beats per minute.

| Users | n | Age, median (years) | Women | Sex not recorded | Body mass index, median ($kg/m^2$) | Body mass index 40 $kg/m^2$ or more | In the largest time-zone region | Resting heart rate, median (bpm) |
| --- | --- | --- | --- | --- | --- | --- | --- | --- |
| Matched | 7,545 | 33 | 83.4% | 0.0% | 28.8 | 5.9% | 67.9% | 61.7 |
| Unmatched | 825 | 36 | 50.1% | 22.9% | 35.5 | 29.9% | 43.6% | 63.8 |

#### S6. Completeness in the pilot

Required days were 14 at baseline, 90 on medication and 14 at six months, counting only days that had passed by the cutoff. A ring night counted when the app marked its sleep record valid. Across all days, including those outside the required windows, the ring recorded 1,933 nights and the CGM 1,220 valid days. Table S4 gives the share by window, and Figure S1A shows each participant's share of required days.

**Table S4.** Share of required days captured in the pilot, by window, for 14 participants.

| Device | Baseline | On medication | Six months | All windows |
| --- | --- | --- | --- | --- |
| Ring | 69.4% of 196 | 73.7% of 1,260 | 59.7% of 196 | 71.5% (1,181 of 1,652) |
| Continuous glucose monitor | 59.7% of 196 | 59.8% of 1,260 | 17.9% of 196 | 54.8% (905 of 1,652) |

#### S7. Pilot endpoints and sensitivity analyses

Table S5 gives every device measure and clinic weight at six months. Changes are days 0 to 89 minus days −14 to −1. Sign test p-values, with zero changes excluded, and q-values are given only for endpoints the protocol names. The q-value controls the false discovery rate within each family. Figure S2 shows each participant's values for the measures in main text Figure 3A to 3G, Figure S3 sleep and steps, and Figure S4 the main measures under alternative analyses. Table S6 gives those alternative analyses in full, and Table S7 the changes at six months.

With all 14 prespecified sign tests in one false discovery rate family, q was 0.036 for resting heart rate, mean glucose and time below 70 mg/dL, and 0.11 to 0.16 for the three primary endpoints (Table S5, last column).

Results did not depend on how much data a participant needed. The one-at-a-time sensitivity run varied the valid CGM day from 12 to 20 hours of readings, the minimum baseline days from 3 to 7, and the minimum days on medication from 5 to 20. Across these 11 variants, time in range 70 to 180 mg/dL, the Metabolic score, time below 70 mg/dL, mean glucose and resting heart rate kept their direction. Mean glucose fell in all 8 participants in every variant.

Before the first dose, values did not move as they later did on medication. From days −14 to −8 to days −7 to −1, resting heart rate fell in 7 of 10 participants (median −1.0 bpm). Mean glucose rose in 4 of 7 (median +1.3 mg/dL).

At enrollment, 4 participants reported past or current use of an obesity medication, and 2 were still taking one. The protocol set no washout period. Neither contributed data to the ring or CGM analyses. Without them, clinic weight fell in all 6 participants at three months (median −6.4%; exact 95% CI −7.7 to −1.9) and at six months (median −13.4%; −19.1 to −2.0).

For glucose percentiles, each participant's readings on valid CGM days were pooled within each window. Median changes, with exact 95% CIs, were: 10th percentile −8.5 mg/dL (−12.0 to −3.0), down in 8 of 8; 25th percentile −9.0 mg/dL (−12.0 to −3.0), down in 8 of 8; 50th percentile −9.0 mg/dL (−14.0 to 0.0), down in 7 of 8; 75th percentile −11.0 mg/dL (−23.0 to 1.0), down in 7 of 8; 90th percentile −13.0 mg/dL (−26.0 to 0.8), down in 7 of 8. Across all valid CGM days, 40.7% of readings below 70 mg/dL fell between midnight and 6 a.m., a quarter of the day.

**Table S5.** Change in every device measure, and in clinic weight at six months, in the clinical pilot.

| Measure | Family | Values | n | Up / down | Median change | Exact 95% CI | Sign test p | q, within family | q, one family |
|---|---|---|---|---|---|---|---|---|---|
| Time in range 70 to 180 mg/dL (points) | Primary | Uncorrected | 8 | 1 / 7 | −2.0 | −6.9 to 1.4 | 0.070 | 0.070 | 0.16 |
| Weight at six months (%) | Primary | Clinic | 8 | 1 / 7 | −8.8 | −19.1 to 7.0 | 0.070 | 0.070 | 0.16 |
| Metabolic score (points) | Primary | Uncorrected | 6 | 6 / 0 | +10.3 | 0.8 to 18.6 | 0.031 | 0.070 | 0.11 |
| Time below 70 mg/dL (points) | Secondary | Uncorrected | 8 | 8 / 0 | +2.3 | 0.3 to 6.9 | 0.008 | 0.063 | 0.036 |
| Time above 180 mg/dL (points) | Secondary | Uncorrected | 8 | 2 / 3 | 0.0 | −2.1 to 0.2 | 1.00 | 1.00 | 1.00 |
| Sleep score (points) | Secondary | Corrected | 12 | 5 / 7 | −3.7 | −7.9 to 2.7 | 0.77 | 1.00 | 1.00 |
| Total sleep time (min) | Secondary | Corrected | 12 | 6 / 6 | −4.4 | −21.5 to 22.1 | 1.00 | 1.00 | 1.00 |
| Sleep onset (h) | Secondary | Uncorrected | 12 | 6 / 6 | −0.02 | −0.09 to 0.27 | 1.00 | 1.00 | 1.00 |
| Sleep end (h) | Secondary | Uncorrected | 12 | 7 / 5 | +0.05 | −0.79 to 0.39 | 0.77 | 1.00 | 1.00 |
| Time awake during sleep (min) | Secondary | Uncorrected | 12 | 6 / 6 | +3.5 | −11.9 to 20.1 | 1.00 | 1.00 | 1.00 |
| Daily steps | Secondary | Uncorrected | 12 | 5 / 7 | −966 | −1,738 to 1,355 | 0.77 | 1.00 | 1.00 |
| HRV (ms) | Protocol analysis plan | Corrected | 12 | 4 / 8 | −2.9 | −8.5 to 1.4 | 0.39 | 0.39 | 0.78 |
| Resting heart rate (bpm) | Protocol analysis plan | Uncorrected | 12 | 11 / 1 | +1.5 | 0.7 to 7.3 | 0.006 | 0.012 | 0.036 |
| Mean glucose (mg/dL) | Protocol analysis plan | Uncorrected | 8 | 0 / 8 | −10.9 | −16.9 to −1.2 | 0.008 | 0.012 | 0.036 |
| Time 70 to 110 mg/dL (points) | Exploratory | Uncorrected | 8 | 5 / 3 | +13.6 | −3.4 to 27.2 | | | |
| Time below 54 mg/dL (points) | Exploratory | Uncorrected | 8 | 6 / 2 | +0.1 | −0.3 to 0.8 | | | |
| Glucose coefficient of variation (points) | Exploratory | Uncorrected | 8 | 1 / 7 | −1.6 | −5.5 to 1.5 | | | |

| Measure | Family | Values | n | Up / down | Median change | Exact 95% CI | Sign test p | q, within family | q, one family |
| --- | --- | --- | --- | --- | --- | --- | --- | --- | --- |
| Overnight glucose (mg/dL) | Exploratory | Uncorrected | 8 | 0 / 8 | −10.1 | −14.4 to −2.3 | | | |
| Overnight heart rate (bpm) | Exploratory | Uncorrected | 12 | 10 / 2 | +2.2 | 0.7 to 5.8 | | | |
| Time in bed (min) | Exploratory | Corrected | 12 | 7 / 5 | +1.2 | −15.8 to 21.1 | | | |
| Deep sleep (min) | Exploratory | Corrected | 12 | 7 / 5 | +2.6 | −5.6 to 7.0 | | | |
| Rapid eye movement sleep (min) | Exploratory | Corrected | 12 | 6 / 6 | −0.2 | −26.0 to 12.1 | | | |

Notes: Up / down counts participants whose mean rose or fell. The exact confidence interval (CI) comes from order statistics and covers at least 95%. Corrected values are relative to the reference panel (Section S3). Weight at six months is the percent change from the pre-medication clinic weight. HRV, heart rate variability. bpm, beats per minute.

**Table S6.** Main pilot measures under alternative analyses.

| Measure | Analysis | n | Up / down | Median change | Exact 95% CI |
| --- | --- | --- | --- | --- | --- |
| Resting heart rate (bpm) | Primary | 12 | 11 / 1 | +1.5 | 0.7 to 7.3 |
| Resting heart rate (bpm) | 28-day baseline | 12 | 10 / 2 | +2.9 | 0.4 to 7.1 |
| Resting heart rate (bpm) | Uncorrected | 12 | 11 / 1 | +1.5 | 0.7 to 7.3 |
| Resting heart rate (bpm) | Corrected | 12 | 10 / 2 | +1.4 | 0.1 to 6.6 |
| HRV (ms) | Primary | 12 | 4 / 8 | −2.9 | −8.5 to 1.4 |
| HRV (ms) | 28-day baseline | 12 | 4 / 8 | −2.3 | −8.4 to 1.4 |
| HRV (ms) | Corrected | 12 | 4 / 8 | −2.9 | −8.5 to 1.4 |
| Overnight heart rate (bpm) | Primary | 12 | 10 / 2 | +2.2 | 0.7 to 5.8 |
| Overnight heart rate (bpm) | 28-day baseline | 12 | 10 / 2 | +3.2 | 0.7 to 5.5 |
| Overnight heart rate (bpm) | Uncorrected | 12 | 10 / 2 | +2.2 | 0.7 to 5.8 |
| Overnight heart rate (bpm) | Corrected | 12 | 10 / 2 | +2.0 | 0.3 to 5.6 |
| Mean glucose (mg/dL) | Primary | 8 | 0 / 8 | −10.9 | −16.9 to −1.2 |
| Mean glucose (mg/dL) | 28-day baseline | 8 | 0 / 8 | −10.9 | −19.5 to −0.6 |
| Mean glucose (mg/dL) | Uncorrected | 8 | 0 / 8 | −10.9 | −16.9 to −1.2 |
| Time in range 70 to 180 mg/dL (points) | Primary | 8 | 1 / 7 | −2.0 | −6.9 to 1.4 |
| Time in range 70 to 180 mg/dL (points) | 28-day baseline | 8 | 1 / 7 | −2.1 | −6.9 to 1.2 |
| Time in range 70 to 180 mg/dL (points) | Uncorrected | 8 | 1 / 7 | −2.0 | −6.9 to 1.4 |
| Time below 70 mg/dL (points) | Primary | 8 | 8 / 0 | +2.3 | 0.3 to 6.9 |
| Time below 70 mg/dL (points) | 28-day baseline | 8 | 8 / 0 | +2.3 | 0.4 to 6.9 |
| Time below 70 mg/dL (points) | Uncorrected | 8 | 8 / 0 | +2.3 | 0.3 to 6.9 |
| Time 70 to 110 mg/dL (points) | Primary | 8 | 5 / 3 | +13.6 | −3.4 to 27.2 |
| Time 70 to 110 mg/dL (points) | 28-day baseline | 8 | 5 / 3 | +13.6 | −3.4 to 29.8 |
| Time 70 to 110 mg/dL (points) | Uncorrected | 8 | 5 / 3 | +13.6 | −3.4 to 27.2 |
| Total sleep time (min) | Primary | 12 | 6 / 6 | −4.4 | −21.5 to 22.1 |
| Total sleep time (min) | 28-day baseline | 12 | 6 / 6 | −6.5 | −21.5 to 17.6 |
| Total sleep time (min) | Uncorrected | 12 | 6 / 6 | +2.2 | −14.6 to 21.0 |
| Total sleep time (min) | Corrected | 12 | 6 / 6 | −4.4 | −21.5 to 22.1 |

| Measure | Analysis | n | Up / down | Median change | Exact 95% CI |
| --- | --- | --- | --- | --- | --- |
| Sleep score (points) | Primary | 12 | 5 / 7 | −3.7 | −7.9 to 2.7 |
| Sleep score (points) | 28-day baseline | 12 | 4 / 8 | −3.4 | −8.6 to 2.7 |
| Sleep score (points) | Uncorrected | 12 | 5 / 7 | −3.6 | −7.7 to 2.3 |
| Sleep score (points) | Corrected | 12 | 5 / 7 | −3.7 | −7.9 to 2.7 |
| Daily steps | Primary | 12 | 5 / 7 | −966 | −1,738 to 1,355 |
| Daily steps | 28-day baseline | 12 | 4 / 8 | −544 | −1,526 to 1,304 |
| Daily steps | Uncorrected | 12 | 5 / 7 | −966 | −1,738 to 1,355 |
| Daily steps | Corrected | 12 | 4 / 8 | −786 | −1,505 to 990 |
| Metabolic score (points) | Primary | 6 | 6 / 0 | +10.3 | 0.8 to 18.6 |
| Metabolic score (points) | 28-day baseline | 6 | 6 / 0 | +10.3 | 0.8 to 18.6 |
| Metabolic score (points) | Uncorrected | 6 | 6 / 0 | +10.3 | 0.8 to 18.6 |

Notes: Corrected values are relative to the reference panel. HRV is shown only relative to the panel. CI, confidence interval; HRV, heart rate variability. bpm, beats per minute.

**Table S7.** Change from baseline to six months (days 150 to 199, at least 3 valid days) in the clinical pilot.

| Measure | n | Up / down | Median change | Exact 95% CI |
| --- | --- | --- | --- | --- |
| Resting heart rate (bpm) | 10 | 8 / 2 | +3.2 | −4.9 to 11.1 |
| HRV (ms) | 10 | 2 / 8 | −5.7 | −13.4 to 14.8 |
| Mean glucose (mg/dL) | 2 | 0 / 2 | −16.4 | not estimable |
| Time in range 70 to 180 mg/dL (points) | 2 | 1 / 1 | +0.6 | not estimable |
| Total sleep time (min) | 10 | 4 / 6 | −19.7 | −52.6 to 39.9 |
| Daily steps | 10 | 4 / 6 | −912 | −6,027 to 2,969 |

Notes: Intervals are not estimable for fewer than 6 participants. CI, confidence interval. HRV, heart rate variability. bpm, beats per minute.

#### S8. Individual records

Figure S1B shows nightly resting heart rate for the 12 participants analyzed for it. The protocol also aims to identify predictors of treatment success. With 14 participants we fitted no prediction model and report the individual records descriptively. The participant in main text Figure 2B and C was chosen by a fixed rule: the most ring nights plus valid CGM days over days −14 to 89, at least one dose increase between scheduled visits, and any data in days 150 to 199, with ties going to the earliest first dose. The rule selected P02. Clinic weights were recorded by visit and are shown at the scheduled visits (Figure S2).

#### S9. Adverse events and laboratory values

Clinical staff recorded adverse events at each visit as yes or no, with a checklist. The form had no field for severity or seriousness, and free-text entries were not analyzed. Two participants had a dose of 0 mg recorded at a later visit. Table S8 gives the adverse events and Table S9 the laboratory values. A few participants had a twelve-month clinic visit by the data cutoff, and both tables include those entries.

**Table S8.** Participants reporting adverse events at each visit, of those who answered the question.

| Visit | Answered | Any adverse event | Nausea or vomiting | Loss of appetite | Headache | Hypoglycemic episode | Abdominal pain | Other |
| --- | --- | --- | --- | --- | --- | --- | --- | --- |
| 1 month | 11 | 6 | 4 | 2 | 1 | | | 3 |
| 3 months | 11 | 6 | 5 | 2 | 1 | 0 | 0 | 3 |
| 6 months | 10 | 4 | 0 | 0 | 2 | 1 | 0 | 2 |
| 12 months | 1 | 0 | 0 | 0 | 0 | 0 | 0 | 0 |

Note: A blank cell means that visit's checklist did not include the item.

**Table S9.** Laboratory values available at each visit: number of participants, and the baseline median.

| Test | Baseline n | Baseline median | 1 month n | 3 months n | 6 months n | 12 months n |
| --- | --- | --- | --- | --- | --- | --- |
| Glycated hemoglobin (%) | 8 | 5.8 | 2 | 3 | 2 | 0 |
| Random glucose (mg/dL) | 9 | 96.0 | 2 | 4 | 2 | 1 |
| Fasting glucose (mg/dL) | 2 | 99.5 | 0 | 0 | 3 | 1 |
| Total cholesterol (mg/dL) | 10 | 189.0 | 2 | 3 | 2 | 0 |
| Triglycerides (mg/dL) | 10 | 98.5 | 2 | 3 | 2 | 0 |
| High-density lipoprotein cholesterol (mg/dL) | 10 | 55.0 | 2 | 3 | 2 | 0 |
| Low-density lipoprotein cholesterol (mg/dL) | 10 | 111.0 | 2 | 3 | 2 | 0 |
| Alanine aminotransferase (U/L) | 7 | 25.0 | 2 | 2 | 3 | 0 |
| Aspartate aminotransferase (U/L) | 7 | 25.0 | 1 | 2 | 3 | 0 |
| Creatinine (mg/dL) | 9 | 0.8 | 2 | 5 | 5 | 2 |
| Estimated glomerular filtration rate (mL/min/1.73 $m^2$) | 8 | 90.0 | 2 | 5 | 4 | 2 |

#### S10. Population secondary results

The within-week rhythm used doses logged within one day of the dose date and not as part of a bulk entry (more than three entries in the same minute). Cycles were 6 to 8 days long, from treatment week 4, with at least 5 nights. Each night is a deviation from that cycle's mean, averaged per user and then across users, in uncorrected values from nights before July 22, 2026. Controls contributed the same calendar nights as their user. The contrast between night 3 and night 0 is the mean of each user's own difference, over users with both nights. It can therefore differ slightly from the difference between the two plotted means. Daily liraglutide doses form no weekly cycles and did not contribute.

The dose analysis used three consecutive logged doses 6 to 8 days apart, starting at least 14 days after the first dose. A dose increase was a second dose higher than the first, and an unchanged dose a second dose equal to it. Dose decreases were not analyzed. The analysis used all logged doses, because most dose increases were logged retrospectively. The change is the second cycle's mean minus the first cycle's mean, with at least 5 nights each, in corrected values. The rise after a dose increase minus that after an unchanged dose was computed within users who had both, and the same cycles were applied to their controls.

**Table S10.** Users against matched controls, change from days −14 to −1.

| Measure | Matched pairs | Users, median change | Controls, median change | Difference, median | 95% bootstrap CI |
| --- | --- | --- | --- | --- | --- |
| Resting heart rate (bpm), days 0 to 89 | 7,545 | +1.47 | −0.03 | +1.69 | 1.57 to 1.80 |
| Overnight heart rate (bpm), days 0 to 89 | 7,539 | +1.30 | +0.04 | +1.42 | 1.30 to 1.61 |
| HRV (ms), days 0 to 89 | 7,538 | −1.87 | −0.18 | −1.84 | −2.06 to −1.61 |
| HRV (ms), days 0 to 89, earlier part of the study period | 2,289 | −1.37 | −0.08 | −1.40 | −1.76 to −1.03 |
| Resting heart rate (bpm), days 150 to 199 | 3,019 | +1.15 | −0.68 | +2.01 | 1.78 to 2.25 |
| HRV (ms), days 150 to 199 | 3,017 | −2.53 | −0.02 | −2.77 | −3.38 to −2.26 |
| Total sleep time (min), days 0 to 89 | 7,451 | +2.2 | −1.4 | +3.7 | 2.8 to 4.8 |
| Sleep score, days 0 to 89 | 7,540 | −0.10 | −0.57 | +0.48 | 0.31 to 0.61 |
| Steps, days 0 to 89 | 7,528 | −48 | −1 | −77 | −133 to −10 |
| Resting heart rate (bpm), false first dose | 5,002 | +0.10 | +0.19 | −0.15 | −0.30 to −0.03 |
| HRV (ms), false first dose | 4,997 | −0.25 | −0.27 | −0.08 | −0.27 to 0.13 |
| Resting heart rate (bpm), uncorrected | 7,211 | +1.73 | +0.28 | +1.65 | 1.51 to 1.78 |

Notes: Changes are relative to the reference panel, except in the uncorrected row. The difference is the median of each pair's difference, with a CI from 1,000 bootstrap resamples of pairs. The HRV row for the earlier part of the study period is a sensitivity analysis, restricted to first doses and nights in that period. CI, confidence interval; HRV, heart rate variability. bpm, beats per minute.

Figure S5 shows the within-week rhythm in resting heart rate, HRV and steps.

HRV was lower on night 3 than night 0 in both groups: users −2.25 ms (−3.13 to −1.37), controls −1.41 ms (−2.54 to −0.28). Users' steps showed no rhythm (night 3 minus night 0, −191; 95% CI −419 to 37). In controls the same contrast was +294 (95% CI −30 to 618).

Figure S6 gives the matched comparison by drug and sex, and Figure S7 self-logged weight by drug.

Users who began the medication log by 14 days after their first dose reduced their self-logged weight by a median 5.7% by three months (95% CI 5.4 to 6.0; n = 1,684) and 7.7% by six months (95% CI 6.6 to 8.5; n = 634). Some users also wore a CGM. Figure S8 shows CGM change in the 49 users with at least 4 valid CGM days in the 14 days before their first dose and 10 in the 90 days after it, and in the 80 with CGM data in the 90 days before it. In the 49 users, mean glucose changed by a median of −3.5 mg/dL (95% CI −8.5 to 0.7).

Figure S11 gives single-group estimates under alternative rules: uncorrected values, a 28-day baseline, at least 14 of 28 baseline and 42 of 84 on-medication nights, day 0 at the start date the user entered when setting up the log, and the false first dose (day 0 moved to 45 days before the first dose, and the 45 days after it compared with the 14 days before it). Without controls, resting heart rate rose a median +1.44 bpm (1.35 to 1.52; n = 8,370).

#### S11. Sensitivity analyses of the matched comparison

These analyses ask whether users and controls differed before the matching window, whether the reference panel correction shapes the comparison, and whether the leaner matched sample limits it. None changes the primary estimates.

For resting heart rate, the weekly difference was close to zero in weeks −10 to −7, before the matching window, and about −0.3 bpm inside it (Table S11; main text, Figure 4A). Inside the window, controls were chosen to resemble their user, so values there are selected. For HRV, users ran about 0.3 ms above their controls both before and inside the window, against a fall of 1.4 to 1.8 ms on medication.

On the same nights, corrected and uncorrected weekly differences agreed within 0.01 bpm for resting heart rate (Figure S9) and 0.06 ms for HRV in every week from −4 to 26. The correction shifts both groups by the same amount, so the difference does not depend on it.

Users left unmatched had a higher body mass index and were more often men (Table S3). Their own change in resting heart rate was smaller than that of matched users. The matched difference fell at a body mass index of 40 $kg/m^2$ or more. Reweighting the pairs to the body mass index band, sex and time-zone region of every user analyzed left it unchanged (Figure S10). The paired version of the within-week rhythm used only pairs in which both had rhythm data, so its interval is wider than the primary one.

**Table S11.** Sensitivity analyses of the matched comparison.

| Analysis | Measure | n | Summary | Estimate (95% CI) |
| --- | --- | --- | --- | --- |
| Weeks −10 to −7, before the matching window | Resting heart rate (bpm) | 5,613 pairs | Mean difference | +0.02 (−0.12 to 0.17) |
| Weeks −6 to −3, inside the matching window | Resting heart rate (bpm) | 6,892 pairs | Mean difference | −0.29 (−0.40 to −0.18) |
| Weeks −10 to −7, before the matching window | HRV (ms) | 5,603 pairs | Mean difference | +0.29 (0.04 to 0.55) |

| Analysis | Measure | n | Summary | Estimate (95% CI) |
| --- | --- | --- | --- | --- |
| Weeks −6 to −3, inside the matching window | HRV (ms) | 6,885 pairs | Mean difference | +0.33 (0.15 to 0.51) |
| Six months, corrected, same nights as uncorrected | Resting heart rate (bpm) | 1,283 pairs | Median difference | +2.07 (1.59 to 2.48) |
| Six months, uncorrected, same nights | Resting heart rate (bpm) | 1,283 pairs | Median difference | +2.10 (1.58 to 2.53) |
| Single-group change, matched users | Resting heart rate (bpm) | 7,545 users | Median change | +1.47 (1.38 to 1.58) |
| Single-group change, unmatched users | Resting heart rate (bpm) | 825 users | Median change | +1.01 (0.66 to 1.33) |
| Reweighted to every user analyzed | Resting heart rate (bpm) | 7,093 pairs | Weighted median difference | +1.70 (1.58 to 1.80) |
| Single-group change, matched users | HRV (ms) | 7,542 users | Median change | −1.87 (−2.03 to −1.71) |
| Single-group change, unmatched users | HRV (ms) | 823 users | Median change | −1.45 (−1.79 to −1.06) |
| Reweighted to every user analyzed | HRV (ms) | 7,086 pairs | Weighted median difference | −1.85 (−2.09 to −1.61) |
| Within-week rhythm, paired within pairs | Resting heart rate (bpm) | 298 pairs | Mean paired difference | +0.62 (−0.42 to 1.66) |

Notes: Differences are users minus matched controls. The six-month rows use nights before July 22, 2026, as every uncorrected population analysis does. Reweighting covered every combination of body mass index band, sex and region among users analyzed, with a weighted median and 1,000 bootstrap resamples of pairs. HRV, heart rate variability. bpm, beats per minute. CI, confidence interval.

#### S12. Hypotheses and results

Table S12 sets out the expectations behind the population analysis: five hypotheses (H1 to H5) and two negative controls (N1 and N2). H1 to H4 unpack the main text's third hypothesis.

**Table S12.** Hypotheses for the population analysis, the source of each expectation, and the result.

| Hypothesis | Source of the expectation | Result (95% CI) | Assessment |
| --- | --- | --- | --- |
| H1. Resting heart rate rises in the first week on medication and is flat in the four weeks before | Rise from the first doses | Users minus controls, days 0 to 6: +1.15 bpm (1.03 to 1.28); weeks −4 and −3: −0.25 and −0.30 bpm | Supported for the rise. Weeks −4 and −3 lie inside the matching window, where controls were selected to resemble users; weeks −10 to −7, before it, gave +0.02 bpm (−0.12 to 0.17) |
| H2. The sustained rise lies within the 1 to 4 bpm reported against placebo | Drug labels | Days 0 to 89: +1.69 bpm (1.57 to 1.80); days 150 to 199: +2.01 bpm (1.78 to 2.25) | Supported |
| H3. Within each dosing week, heart rate peaks and HRV dips 1 to 3 nights after the dose | Time to peak concentration of 1 to 3 days | Night 3 minus night 0, heart rate: users +1.56 (1.09 to 2.02), controls +0.83 (0.23 to 1.42), difference +0.73 (−0.03 to 1.48) bpm | Partly supported: the pattern is present in users, and part of it appears in controls on the same nights |
| H4. Heart rate rises more after a dose increase than after an unchanged dose | Dose-dependent heart rate rise in the labels | Increase minus unchanged: users +0.27 (0.11 to 0.43), controls +0.07 (−0.10 to 0.25), difference +0.20 (−0.04 to 0.44) bpm | Partly supported: the users' estimate excludes zero; the difference from controls does not |
| H5. Weight and glucose fall, measured by instruments other than the ring | Trial outcomes | Weight, medication log begun by day 14: −5.7% (−6.0 to −5.4) at three months (n = 1,684); mean glucose −3.5 mg/dL (−8.5 to 0.7; n = 49) | Supported for weight; glucose in the expected direction in a small subgroup |
| N1. No change at a false first dose 45 days early | No medication yet | Users minus controls: −0.15 bpm (−0.30 to −0.03) | Largely supported: the gap is a tenth of the gap on medication, though its interval excludes zero. Its window overlaps the matching window; weeks −10 to −7, before it, gave +0.02 bpm (−0.12 to 0.17) |
| N2. Steps show no rhythm within the dosing week | No route from dose timing to walking | Night 3 minus night 0, users −191 (−419 to 37) steps | Supported in users. Controls' contrast was +294 (−30 to 618) |

Notes: bpm, beats per minute. CI, confidence interval. HRV, heart rate variability.

#### S13. Resting heart rate rise and weight reduction

This exploratory analysis asked whether users whose resting heart rate rose more also lost more weight. It used the 1,369 users with a heart rate change over days 0 to 89 who began the medication log by 14 days after their first dose and logged a weight at three months. The rank (Spearman) correlation between the heart rate change and the percent weight change was −0.15 (95% CI −0.21 to −0.10, from 2,000 bootstrap resamples of users), so larger rises went with larger losses. The third of users with the largest rises (median +5.6 bpm) lost a median 6.7% of their weight, against 5.0% in the third with the smallest (median −1.6 bpm).

The correlation was −0.15 (95% CI −0.24 to −0.06) in users of semaglutide and −0.17 (−0.23 to −0.10) in users of tirzepatide. At six months it was −0.19 (95% CI −0.27 to −0.11; 542 users), and the third with the largest rises had lost a median 9.8%, against 5.2% in the third with the smallest. Both heart rate and weight could reflect how consistently the medication was taken. The correlation is too weak to predict an individual's weight reduction.

### Supplementary figure legends

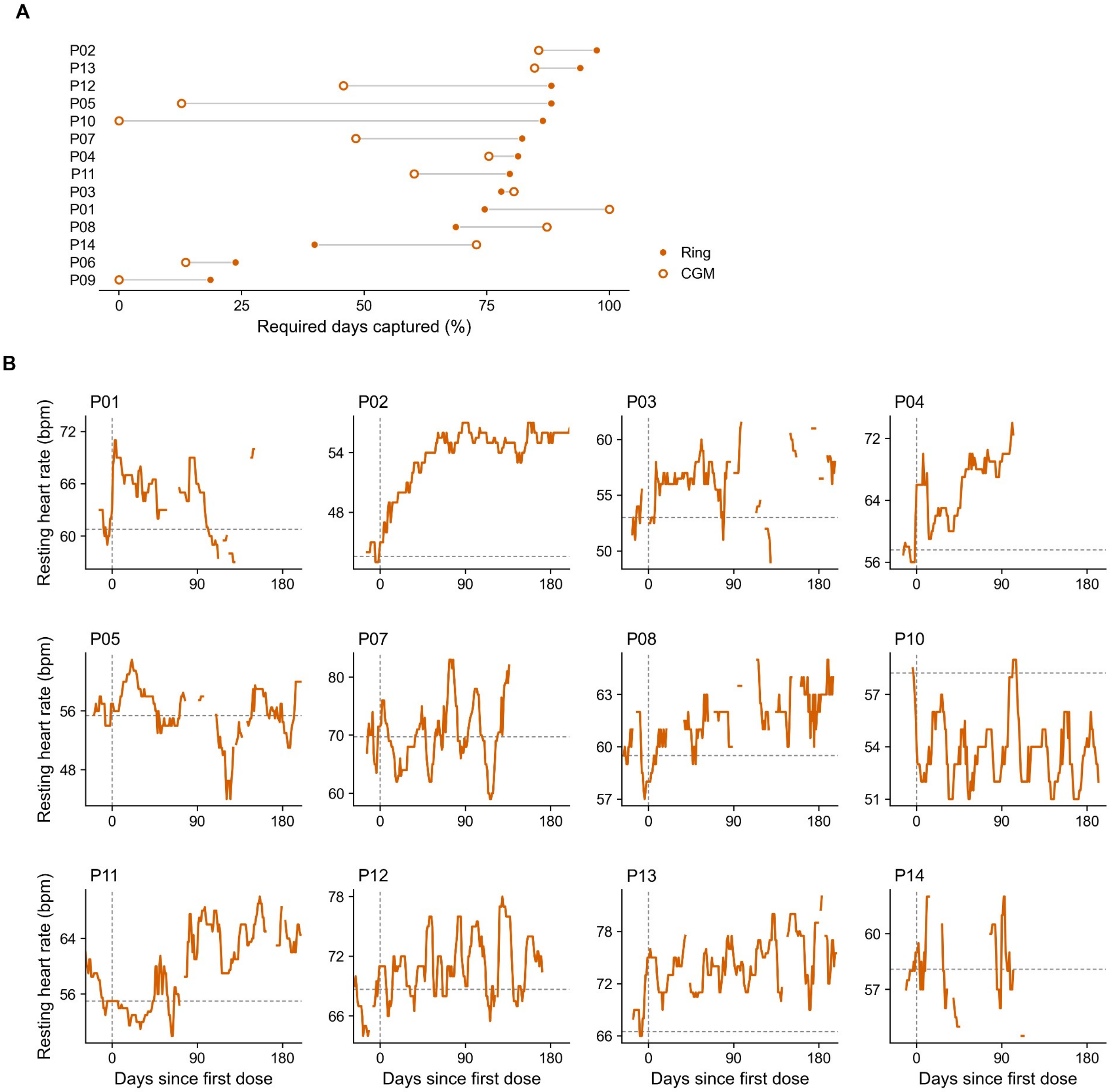


**Figure S1. Each participant's record.** (A) Share of required days captured by the ring (filled circles) and the continuous glucose monitor (CGM; open circles), sorted by the ring; a line joins each participant's two values. (B) Nightly resting heart rate in the 12 participants analyzed for it, as a 7-night rolling median. Dashed lines mark that participant's baseline mean (days −14 to −1) and the first dose. bpm, beats per minute.

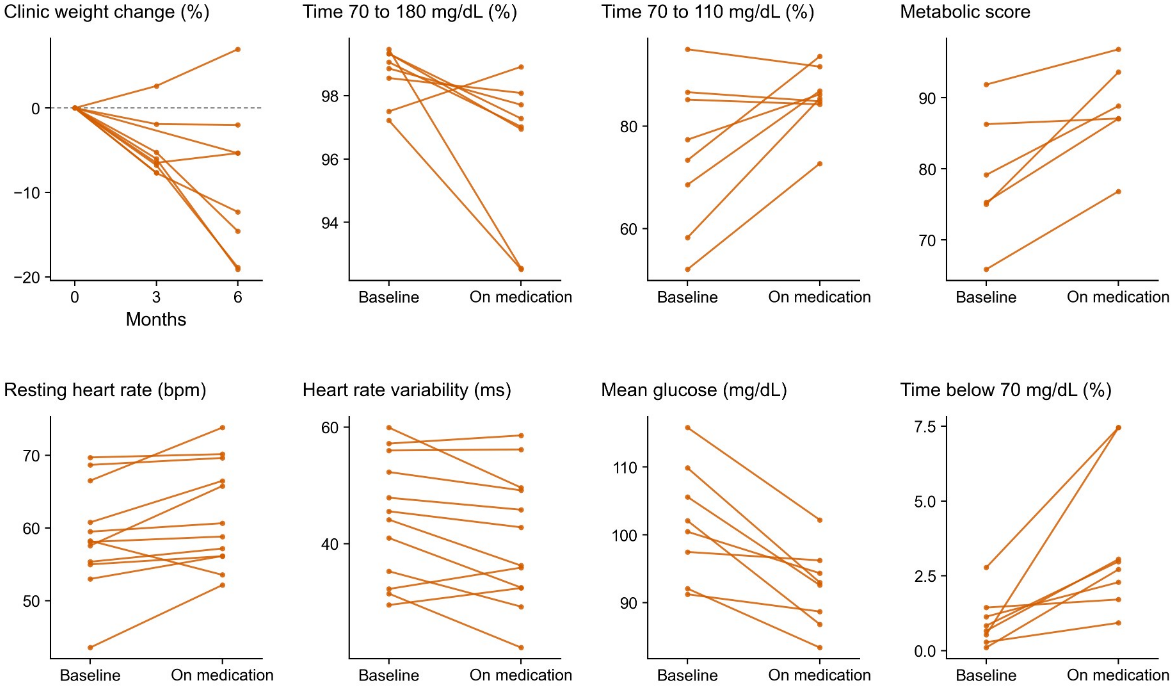


**Figure S2. Each participant's values for the measures in main text Figure 3A to 3G.** Lines join each participant's baseline (days −14 to −1) and on-medication (days 0 to 89) means. Clinic weight is the percent change from the pre-medication visit at three and six months. The change in heart rate variability is relative to the reference panel. bpm, beats per minute.

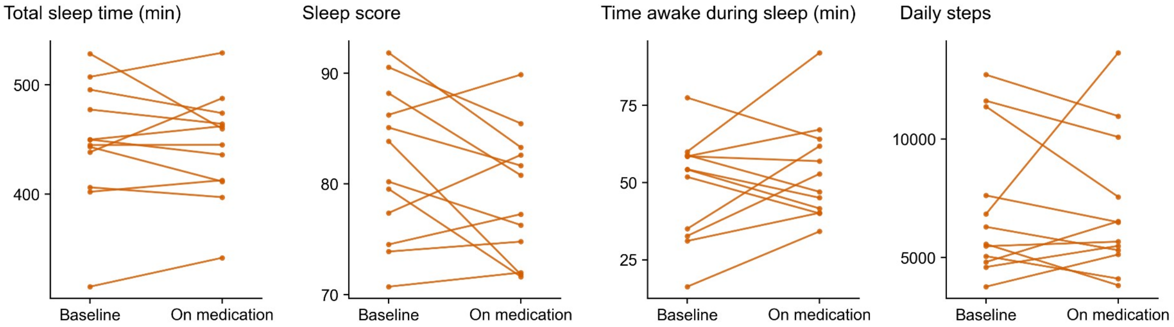


**Figure S3. Sleep and steps did not change consistently in the pilot.** Baseline (days −14 to −1) and on-medication (days 0 to 89) values, one line per participant, for total sleep time, sleep score, time awake during sleep and daily steps. Changes in total sleep time and sleep score are relative to the reference panel. Table S5 gives each median change with its exact 95% confidence interval.

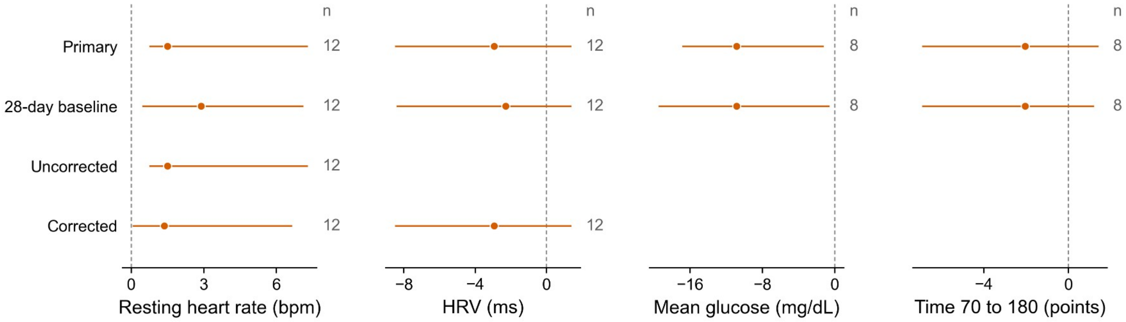


**Figure S4. Each main pilot result kept its direction under every alternative analysis.** Median change with its exact 95% confidence interval; numbers are participants. Alternatives are a 28-day baseline, and uncorrected and corrected values. HRV, heart rate variability. bpm, beats per minute.

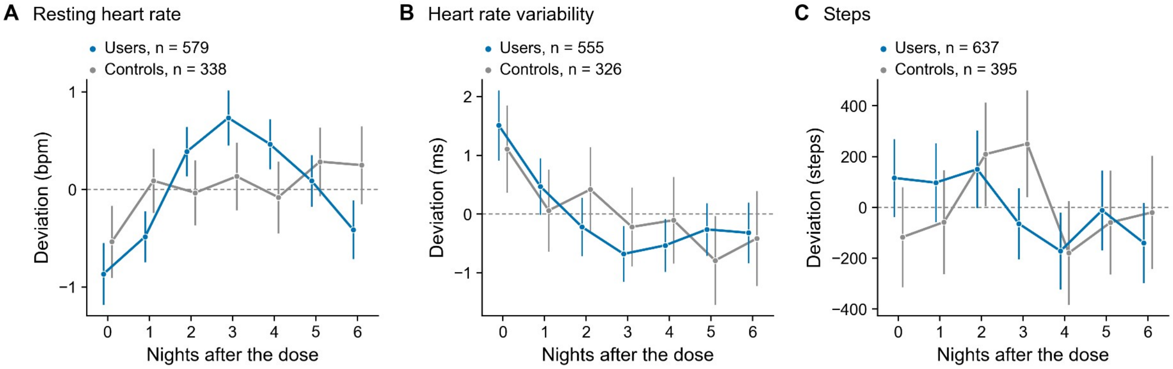


**Figure S5. Resting heart rate peaked on night 3 after a dose in users, and controls showed part of the same pattern.** Deviation from each dosing week's mean, nights 0 to 6 after a dose, for (A) resting heart rate, (B) heart rate variability (HRV) and (C) steps, in users (blue) and their matched controls on the same calendar nights (gray). Means with 95% confidence intervals, in uncorrected values; n is users. bpm, beats per minute.

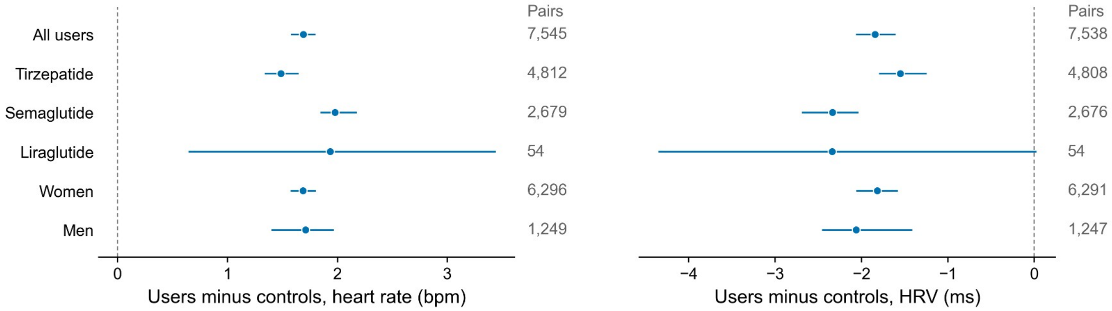


**Figure S6. The heart rate difference from matched controls held for each drug and both sexes.** Users minus controls over days 0 to 89, median with 95% bootstrap confidence interval; numbers are matched pairs. HRV, heart rate variability. bpm, beats per minute.

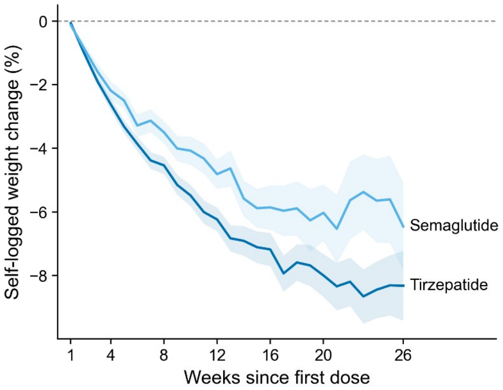


**Figure S7. Self-logged weight fell steadily on both main drugs.** Change from the starting weight in users who began the medication log by 14 days after their first dose, by drug; mean and 95% confidence interval.

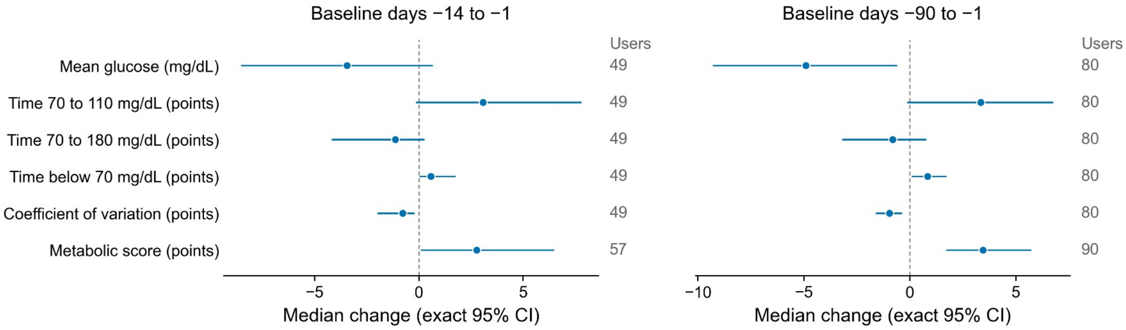


**Figure S8. Glucose measures changed little in the few users with continuous glucose monitor (CGM) data around their first dose.** Change in CGM measures with a 14-day and a 90-day baseline; median and exact 95% confidence interval; numbers are users.

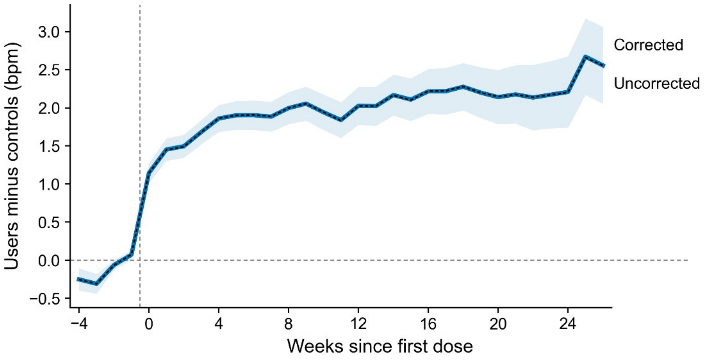


**Figure S9. The reference panel correction did not change the comparison with controls.** Weekly users-minus-controls difference in resting heart rate, corrected (blue line, with its 95% confidence interval) and uncorrected (dashed black line) on the same nights; the two lines overlap. Both use nights before July 22, 2026, as every uncorrected population analysis does, so the late weeks hold fewer nights than main text Figure 4A. bpm, beats per minute.

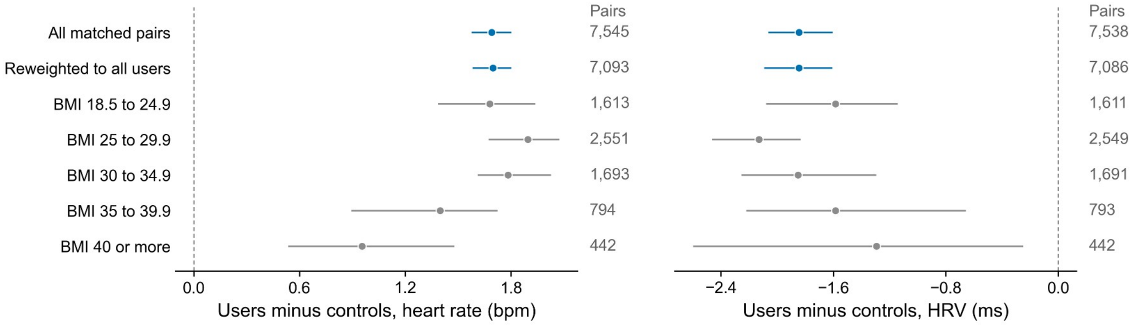


**Figure S10. The heart rate difference held across body mass index (BMI) bands below 40 $kg/m^2$ and was smaller at 40 or more; reweighting to every user analyzed left it unchanged.** Users minus matched controls over days 0 to 89, median with 95% bootstrap confidence interval; numbers are pairs. HRV, heart rate variability. bpm, beats per minute.

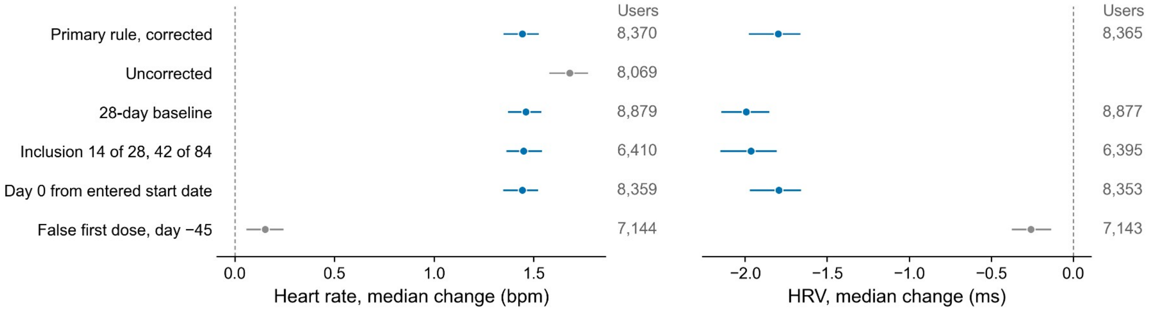


**Figure S11. Single-group changes were similar under alternative rules, and the false first dose gave a change about a tenth as large.** Median change in users without controls, with exact 95% confidence interval; numbers are users. Gray marks uncorrected values and the false first dose. HRV, heart rate variability. bpm, beats per minute.
