## Supplement 2: STROBE checklist for "Smart ring and continuous glucose monitoring during initiation of GLP-1-based therapy: a prospective clinical pilot and a retrospective matched analysis of 7,545 ring users"

STROBE checklist for cohort studies (Strengthening the Reporting of Observational Studies in Epidemiology). Section numbers refer to the main text; S numbers refer to Supplement 1.

| Item | Recommendation | Where reported |
| --- | --- | --- |
| 1a | Indicate the study's design with a commonly used term in the title or the abstract | Title; Abstract, Methods |
| 1b | Provide an informative and balanced summary of what was done and what was found | Abstract |
| 2 | Explain the scientific background and rationale | 1 Introduction, paragraphs 1 to 4 |
| 3 | State specific objectives, including any prespecified hypotheses | 1 Introduction, final paragraph |
| 4 | Present key elements of study design early in the paper | 2.1 Clinical pilot: design and participants; 2.2 Retrospective population cohort and matched controls; Figure 1 |
| 5 | Describe the setting, locations and relevant dates, including recruitment, exposure, follow-up and data collection | 2.1 (one site, recruitment clinics, months of first doses, data cutoff); 2.2 (population dates); S1 |
| 6a | Give the eligibility criteria, the sources and methods of selection, and methods of follow-up | 2.1; 2.2; S1; S4 |
| 6b | For matched studies, give matching criteria and the number of exposed and unexposed | 2.2; 3.4; S5; Tables S2 and S3 |
| 7 | Clearly define all outcomes, exposures, predictors, potential confounders and effect modifiers | 2.5 Outcomes; S2 |
| 8 | For each variable of interest, give sources of data and details of methods of measurement | 2.1 (clinical records); 2.4 Devices and measures; S2; S3 |
| 9 | Describe any efforts to address potential sources of bias | 2.4 (reference panel); 2.2 (matched controls); 2.6 (false first dose, weeks before the matching window); S3; S5; S11 |
| 10 | Explain how the study size was arrived at | 2.6 and S1 (target accrual 20); S4 (population cohort) |
| 11 | Explain how quantitative variables were handled in the analyses | 2.6; S2 |
| 12a | Describe all statistical methods, including those used to control for confounding | 2.2; 2.6; S5; S10 |
| 12b | Describe any methods used to examine subgroups and interactions | 2.6 (drug, sex, body mass index band); Figures S6 and S10 |
| 12c | Explain how missing data were addressed | 2.6 (complete case, no imputation) |
| 12d | If applicable, explain how loss to follow-up was addressed | 2.6; S6 |
| 12e | Describe any sensitivity analyses | 2.6; S7; S11 |
| 13a | Report numbers of individuals at each stage of the study | 3.1; 3.4; Figure 1; Table S1 |
| 13b | Give reasons for non-participation at each stage | 3.1; Figure 1B. The five withdrawals before the first dose were primarily due to insurance denial of the prescription |
| 13c | Consider use of a flow diagram | Figure 1 |

| Item | Recommendation | Where reported |
| --- | --- | --- |
| 14a | Give characteristics of study participants | Table 1; Table S3 |
| 14b | Indicate the number of participants with missing data for each variable of interest | Table 1; Tables S4 and S5 |
| 14c | Summarise follow-up time | 3.2; Figure 2; Table S4 |
| 15 | Report numbers of outcome events or summary measures over time | 3.3; 3.4; Tables S5, S7 and S10 |
| 16a | Give unadjusted estimates and, if applicable, adjusted estimates and their precision | 3.3; 3.4; Tables S5 and S10 |
| 16b | Report category boundaries when continuous variables were categorized | 2.5 (glucose ranges); Figure S10 (body mass index bands) |
| 16c | If relevant, consider translating estimates of relative risk into absolute risk | Not applicable |
| 17 | Report other analyses done, such as subgroups and sensitivity analyses | 3.3; 3.4; S7; S10; S11 |
| 18 | Summarise key results with reference to study objectives | 4 Discussion, paragraph 1 |
| 19 | Discuss limitations, including sources of potential bias or imprecision | 5 Strengths and limitations |
| 20 | Give a cautious overall interpretation of results | 4 Discussion; 6 Conclusion |
| 21 | Discuss the generalisability of the study results | 5 Strengths and limitations, final paragraph; S11 |
| 22 | Give the source of funding and the role of the funders | Source of funding; Author contributions |
